# Robust cancer outcome prediction across tumor types with bulk gene expression embeddings

**DOI:** 10.64898/2026.12.22.26371247

**Authors:** Ahmedreza Iranpour, Carlos Manuel Garcia Fernandez, Lisa de Groot, Dieter Stoker, Joske Ubels, Jeroen de Ridder

**Affiliations:** Princess Máxima Center for Pediatric Oncology, Utrecht, The Netherlands; Center for Molecular Medicine, UMC Utrecht, Utrecht, The Netherlands; Oncode Institute, Utrecht, The Netherlands; SkylineDx, Rotterdam, The Netherlands

## Abstract

Gene-expression profiling has long promised to personalize cancer treatment, yet many classifiers struggle to make clinical impact: performance collapses once the population, platform or protocol changes. Foundation models were expected to close this gap and have not. We show that the transfer step is a central reason: pooling a model’s gene embeddings into one vector discards the gene axis that carries the signal. We introduce FoundationDX, which combines reconstructive and joint-embedding pretraining with matrix factorization based transfer learning that can leverage the entire embedding and retain gene identity. Without any batch correction, and pretrained on ∼23.000 unlabeled tumor profiles, FoundationDX retains prognostic performance across external cohorts in multiple cancer types where baseline models and published expression foundation models fail, and transfers between measurement platforms. Its predictions resolve into gene-level signals that recover recognizable tumor biology. This robust and interpretable prediction offers a realistic path to clinically applicable gene expression classifiers.

## Main Text

Tumor gene-expression profiling has long promised personalized cancer medicine. The field was founded on two studies: molecular classification of acute leukaemia and expression-based prediction of breast-cancer outcome (*1*, *2*), which showed that tumors can be classified and outcomes predicted directly from the transcriptome. Since then, machine learning has generated thousands of published signatures stratifying patients by molecular subtype, prognosis and treatment response (*3*). Yet across cancer types only a handful – such as MammaPrint (*4*) and Oncotype DX (*5*) – have reached the clinic (*6*).

Regulation and shifting clinical practice can hamper clinical use, but many signatures fail at the first hurdle: they do not generalize beyond their training cohort. Signatures that perform well *in-domain* (same population, platform and pipeline) often fail once any of these shift, and further tuning does not help (*7*, *8*). Collecting more data does not solve this. Assembling a cohort large enough to train on takes years, and in those years the platforms and pipelines move on, so the data are measured differently by the time the classifier is built. Harmonization is not a way out either: technical shifts are confounded with genuine biological differences between cohorts, so correcting one removes the other.

Bulk gene expression remains attractive for clinical diagnostics: it is inexpensive, robust in routine workflows, and decades of profiling across nearly every cancer type provide follow-up and phenotypic diversity that single-cell and spatial assays cannot yet match. Self-supervised foundation models can exploit this fragmented resource: pretraining on large unlabelled compendia teaches the general structure of gene expression once, leaving the small, labelled cohort to identify what matters for the outcome. This training is in two phases: pretraining and transfer learning (Fig. 1A).

**Fig. 1.**
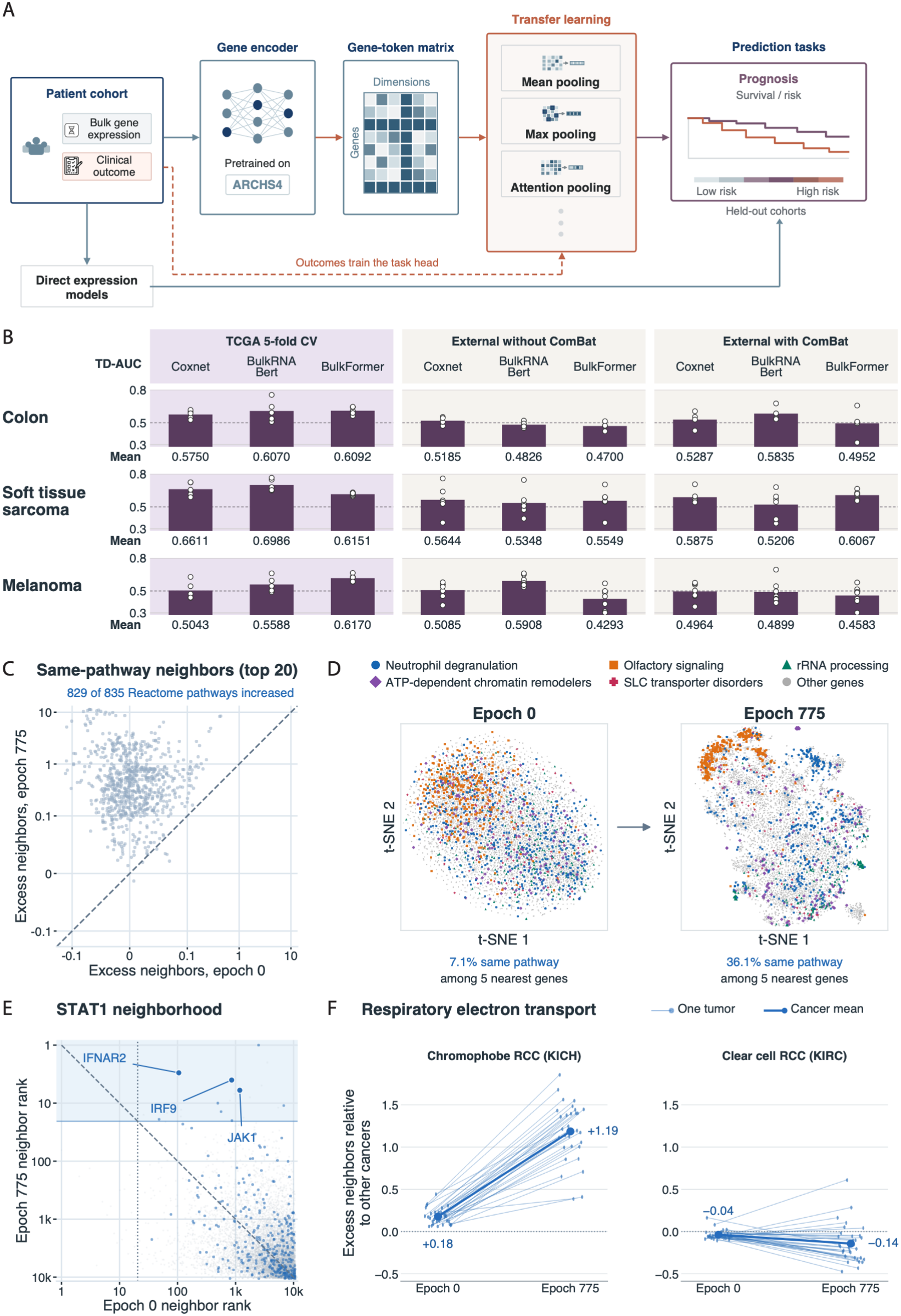
Survival prediction across cohorts and gene neighborhoods learned during pretraining. (**A**) Bulk gene expression foundation models. An encoder pretrained on ARCHS4 converts each profile into a gene-by-128-dimension token matrix, which is pooled and passed to a task head trained on outcomes. Direct models use expression itself. (**B**) Time-dependent area under the receiver operating characteristic curve (TD-AUC) for Coxnet, BulkRNABERT, and BulkFormer in fivefold cross-validation on The Cancer Genome Atlas (TCGA) and in external cohorts after TCGA training, without and with ComBat (Table S2). ComBat used training and test expression jointly. Dots, folds or cohorts; bars, unweighted means; dashed lines, 0.5. (**C**) Each pathway scored on the number of same-pathway genes among the 20 nearest neighbors in the embedding, in excess of chance, for each Reactome pathway before (epoch 0) and after (epoch 775) pretraining. Each dot is one pathway. (**D**) Aligned t-SNE maps of gene tokens with five biggest Reactome pathways with no overlapping genes highlighted. Percentages, same-pathway genes among the five nearest neighbors in the t-SNE of highlighted genes. (**E**) Reactome genes ranked by token cosine similarity to STAT1. Blue, interferon signaling genes; shading, 20 nearest neighbors after pretraining. (**F**) Respiratory electron transport in chromophobe (KICH) and clear cell (KIRC) renal cell carcinoma. Excess same-pathway neighbors relative to the mean of the other 32 cancer types. Thin lines, tumors (32 per group); thick lines, means.

First, pretraining learns the representation: it expands each gene from a single expression value into a vector of k learned dimensions capturing the gene’s behaviour in the context of the other genes in the sample, much as a language model represents “bank” differently in “the river bank” and “withdrew money from the bank”. The first bulk gene-expression foundation (BGF) models, BulkRNABert (*9*) and BulkFormer (*10*) among them, learn a representation by reconstructing raw expression, which contains both biological signal and noise.

Second, transfer learning uses the representation for a downstream prediction. Clinical datasets are small, often a few hundred patients against more than 20,000 genes, and pretraining expands each gene into *k* dimensions, making this *k*-fold worse. The few published BGF studies therefore pool the representation, report one pooling choice and evaluate in-domain. Where pretraining objectives are compared at length, the transfer step is hardly investigated at all, and, to our knowledge, none treats pooling as a design choice to be tested rather than a convention from text and vision. We show that pooling is where the signal is lost: pooled embeddings fail to beat logistic regression on raw expression, even in-domain, whichever pooling operation is used.

We here introduce FoundationDX, a foundation model that couples a combined reconstructive and joint-embedding pretraining loss to a supervised low-rank bilinear (LRB) head for transfer. LRB keeps the gene axis, learning combinations of genes and embedding features while constraining model complexity, the central difficulty when adapting a ∼20,000 × *k* representation from a few hundred labelled samples. Every prediction thus decomposes exactly, separating the gene’s own expression contribution from what the model reads from the rest of the profile, enabling detailed biological interpretation of the predictions, which points to recognizable tumor biology.

The resulting classifiers are robust to domain shift across platforms, cancer types and populations. We never train for this robustness: no domain label, no target cohort and no batch correction enters the model, so the invariance has to come from the representation itself. FoundationDX thus allows learning from decades of archived expression data across technologies, a realistic path to the clinical implementation that bulk profiling has long promised.

### Existing BGF models fail out of domain

We illustrate the out-of-domain problem on colon adenocarcinoma (COAD), cutaneous melanoma (SKCM) and soft tissue sarcoma (SARC), which have published prognostic expression signatures (*11*–*13*) ; breast cancer (BRCA), a fourth, is examined in Figure 5. A penalised Cox model trained on TCGA reaches a TD-AUC for progression-free survival of 0.58 in COAD, 0.66 in SARC and 0.50 in SKCM in five-fold cross-validation, but falls to 0.52 and 0.56 in external COAD and SARC cohorts. ComBat does not recover this (Fig. 1B). The published BGF models BulkRNABert and BulkFormer show the same pattern: with ComBat, TD-AUC in external colon and sarcoma cohorts is 0.58 and 0.52, against 0.61 and 0.70 in-domain respectively, and in melanoma BulkRNABert falls from 0.56 in-domain to chance level (0.49).

To understand why BGF models do not outperform far simpler models, we separate two questions: (a) does pretraining yield a biologically meaningful representation, and (b) if so, does transfer learning leverage it?

### Coherence probes guide pretraining and reveal learned biology

As a lower reconstruction loss does not by itself mean that a model has learned more biology, we select the pretraining strategy on validation loss and two ‘coherence probes’: whether genes from the same pathway (pathway probe) and similar patients (sample probe) lie close together in the embedding. We pretrain 15 models on ∼23,000 bulk RNA-seq tumor samples from ARCHS4 (*14*), varying the masking strategy and objective (Supplementary Table 1). Combining expression reconstruction with joint-embedding (JEPA) alignment(*15*),, with both views restricted to 1,000 genes, performs best on both probes (architecture in Supplementary Fig. 1, probe performance in Supplementary Fig. 2A). The two objectives complement each other: JEPA alone barely beats chance at retrieving pathways and the combined loss beats reconstruction alone (Supplementary Fig. 2B). JEPA aligns views of the same sample rather than reproducing expression values, so it need not model technical noise and organises samples by identity; on the patient probe the combined loss outperforms reconstruction (Supplementary Fig2A). Relative to the randomly initialised model at epoch 0, which already carries the expression correlation structure, pathway members become more likely to be each other’s nearest neighbours for almost all Reactome pathways (Fig. 1C,D). JAK1, for example, moves towards STAT1 and interferon-response genes (Fig. 1E), recapitulating the canonical axis in which JAK1 phosphorylates STAT1 downstream of interferon receptors (*16*). This organisation is also cancer-specific: respiratory electron transport, the pathway converging most differently between cancer types, converges in kidney chromophobe (KICH) but not clear-cell renal carcinoma (KIRC) (Fig. 1F, Supplementary Fig. 2B), mirroring the mitochondrial differences between the two (*17*). No pathway annotation or outcome label enters pretraining, yet the model recovers which genes act together, and in which tumors.

### Pooling discards signal that a linear model recovers from raw expression

We next evaluate transfer learning on mutation status prediction, a benchmark of varying difficulty with high-confidence labels and an expected effect in gene expression. We curate 100 tasks, each a driver gene within a cancer type, spanning 49 genes and 16 cancer types (Methods). Logistic regression (LR) and random forest trained on raw expression agree closely (Pearson r = 0.97; mean absolute AUPRC difference 0.043; Supplementary Fig. 3A), so we treat their performance as an approximate ceiling. In five-fold cross-validation, LR outperforms all transfer learning approaches using a pooled embedding, despite the embedding being pretrained on far more data. The pooling method (mean, max, attention or multi-head attention) makes little difference (Pearson r > 0.98; Fig. 2A; Supplementary Fig. 3B). BulkRNABert, pretrained on TCGA itself, performs best of the pretrained models, yet still falls short of LR and random forest (Fig. 2B). Even on the easiest tasks (AUPRC > 0.85) a deficit remains: pooling discards task-relevant information even where signal is abundant.

**Fig. 2.**
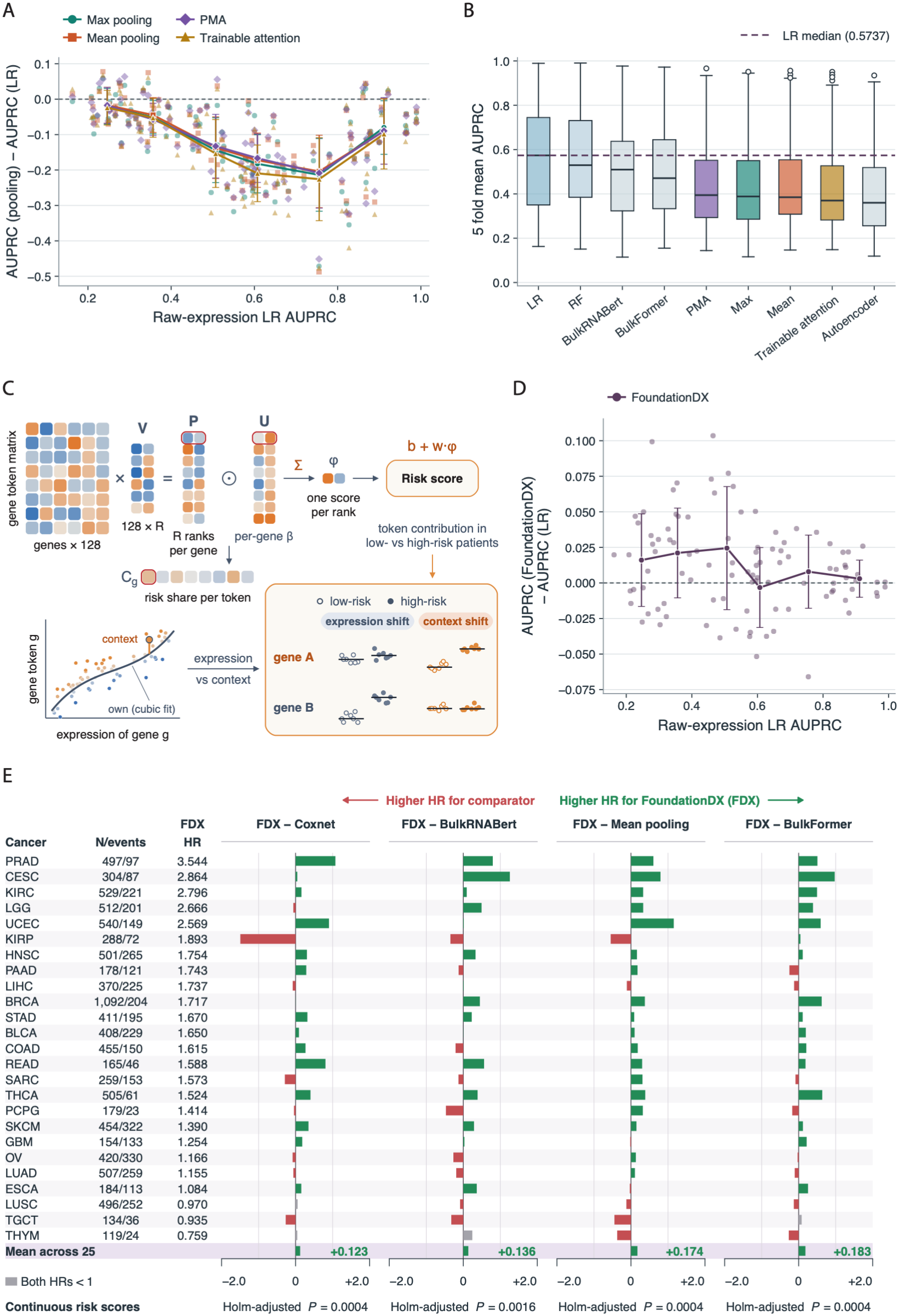
Pooling and low-rank bilinear readout for mutation and survival prediction. (**A**) Area under the precision–recall curve (AUPRC) of each pooling method minus that of logistic regression (LR) on raw expression, for 100 cancer–mutation tasks in The Cancer Genome Atlas (TCGA). Small markers, tasks (mean of five test folds); connected markers, mean ± SD in six LR quantile bins. (**B**) AUPRC across the tasks in (A), ordered by median. Boxes, interquartile range and median; whiskers, 1.5 interquartile ranges; dashed line, LR median. RF, random forest; PMA, pooling by multihead attention; attention; trainable attention; Autoencoder, masked-autoencoder comparator. (**C**) FoundationDX projects gene tokens through V, multiplies the projections (P) by gene weights U, and sums over genes; an affine readout of the R scores (*φ*) gives the risk score. Each gene’s contribution is split into a part explained by its own expression (cubic fit) and a context part. (**D**) FoundationDX minus LR AUPRC, as in (A). (**E**) Progression-free survival in 25 TCGA cancers. Hazard ratios (HRs) compare patients above and below the median cross-validated risk score. Bars, FoundationDX (FDX) HR minus comparator HR; gray, both HRs below 1; bottom row, unweighted mean. N/events, patients and events. For continuous risk scores standardized within each cancer and held-out fold, we compared the log partial likelihoods of cancer-stratified Cox models using 10,000 paired bootstrap resamples of patients within each cancer and fold, with Holm correction for four two-sided comparisons.

### Low rank bilinear factorization transfer learning recovers signal in mutation tasks

Pooling collapses the gene axis, so information spread across the gene-by-dimension embedding cannot be recovered. In text and images pooling works because attention has already mixed context into every token and word identity varies; in gene expression each token is always the same gene, so identity is aligned across samples and pooling discards it, diluting prognostic signal concentrated in a few genes among ∼20,000 others. We therefore propose a low-rank bilinear (LRB) readout (Fig. 2C), used before in multimodal learning and computer vision(*18*, *19*) but not, to our knowledge, for molecular data. LRB gives every gene its own readout of its token, learning a small set of directions in embedding space (the features worth looking for) and a weight per gene and direction, so different genes can be read for different aspects of their context. The prediction is the sum of these per-gene readouts. Both factor matrices (gene × rank and embedding dimension × rank) are learned with supervision at a rank far below either dimension (Methods), so the head reads the full embedding with few parameters, as a typical clinical cohort requires.

Applied to the 100 mutation tasks, LRB matches LR on raw expression (mean ΔAUPRC of 0.012; Fig. 2D) and outperforms it on 65 tasks, with slight gains where LR performs relatively poorly. As LR approximates the ceiling we expect parity and LRB achieves this. Notably, the embedding is unchanged across these comparisons, and only the transfer learning differs. Thus, what could be interpreted as a limit of the pretrained representation is in fact a limit of how it was read. We call the selected pretraining architecture (combined loss, 1,000-gene views) combined with LRB transfer FoundationDX and use it for all remaining analyses.

### FoundationDX outperforms other approaches in survival prediction

We next apply FoundationDX to progression-free survival, a clinically relevant endpoint, in 25 TCGA cancer types with five-fold cross-validation, training the LRB head with the Cox loss as proposed in DeepSurv (*20*, *21*). We compare it with penalized Cox regression, mean pooling on the same embedding, BulkRNABert and BulkFormer, measuring risk separation by the hazard ratios (HRs) of a median split on risk scores (Methods; TD-AUC and C-index in Supplementary Fig. 4A-B). On average, FoundationDX achieves slightly stronger risk stratification than all comparators (Fig. 2E).

Differences vary by cancer type, and large differences can be driven by few events: in KIRP, where FoundationDX is outperformed by all comparators except BulkFormer, the gap to Coxnet is determined by only 11 events among patients the two models classify discordantly (one high-risk, the other low-risk); in READ, where FoundationDX outperforms, the difference rests on only 10 events. The in-domain gain is modest yet significant. The true test, however, is out-of-domain performance: many signatures perform well in-domain yet fail on new platforms or populations because they exploit cohort-specific structure.

### FoundationDX survival predictions decompose into gene-level and context signals

In the four cancers analysed out-of-domain (colon, breast, melanoma and soft tissue sarcoma), we adjust the HR between FoundationDX risk groups for known clinical variables, since a prognostic score is useful only if it adds to them (Fig. 3A). TCGA-SKCM (melanoma) is the only TCGA dataset dominated by metastatic samples (77%); primary/metastatic status carries a strong prognostic signal (HR = 0.68, p = 0.03), yet even corrected for this the HR between low- and high-risk patients changes little (1.50 to 1.35). The other cancer types include only primary tumors, so we correct for age, stage, subtype and, for SARC, histology. In all four cancers the HR remains above 1; only in COAD is the added prognostic information not significant at p < 0.05 (likelihood ratio test, p = 0.1 for COAD, 0.007, 0.02 and 0.007 for BRCA, SKCM and SARC respectively). FoundationDX is thus not simply recovering prognostic signal already captured in the clinical variables.

**Fig. 3.**
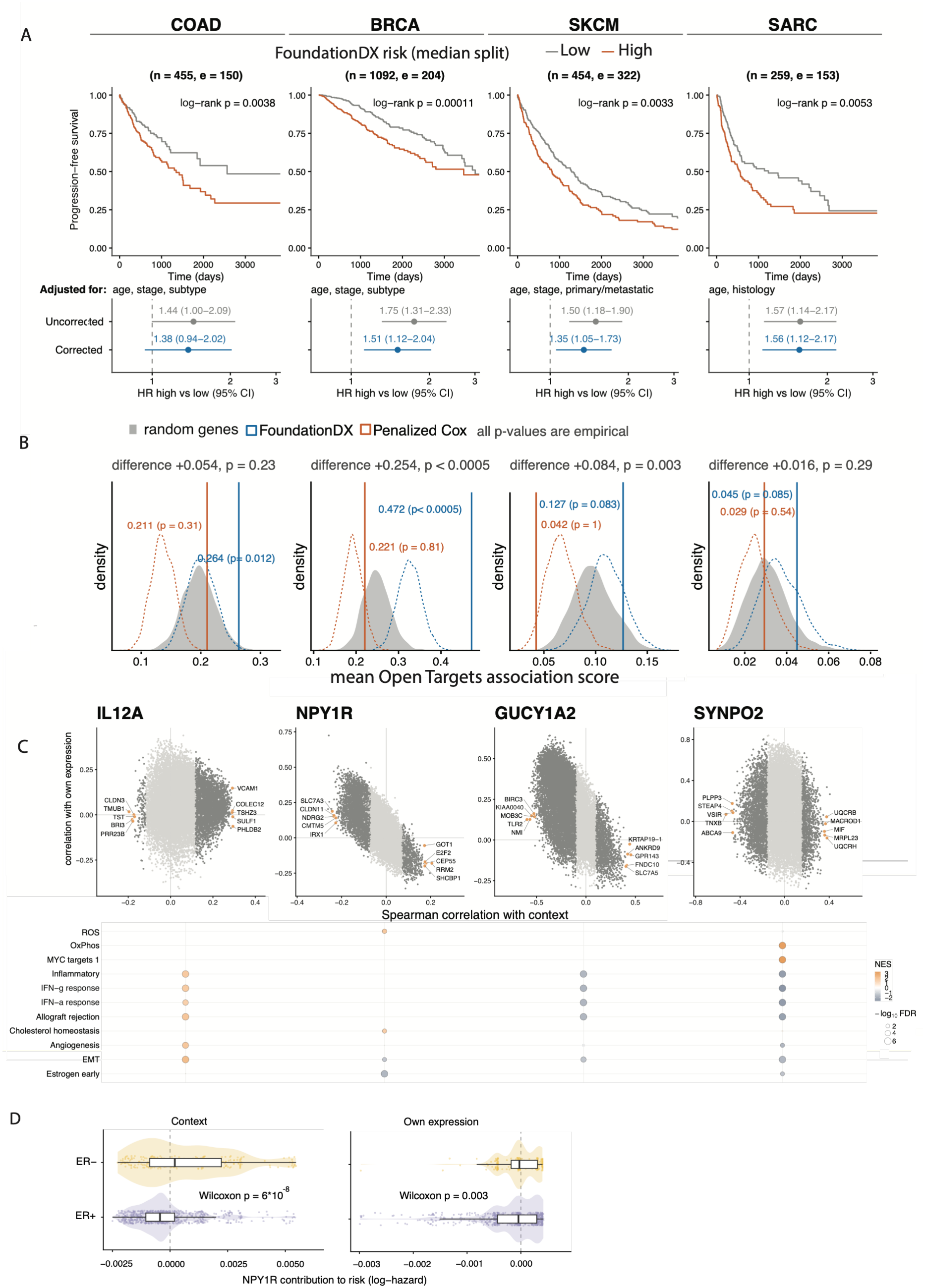
Pretraining recovers known biology. (**A**) Kaplan-Meier estimates of progression-free survival in The Cancer Genome Atlas for colon adenocarcinoma (COAD), breast cancer (BRCA), cutaneous melanoma (SKCM), and sarcoma (SARC), by cross-validated risk group (median split). n is the number of patients; e the number of events. Forest plots, high-versus-low hazard ratios (HRs) with 95% confidence intervals before (gray) and after (blue) adjustment for the indicated clinical variables, p-values are log-rank. (**B**) Mean Open Targets gene–disease association score of the 100 genes with the largest risk share (FoundationDX) or selected by penalized Cox regression (vertical lines). Shading, random 100-gene sets; dotted curves, sets matched to each model’s genes on PubMed mentions. P-values compare each model with random sets; "difference" compares the models. (**C**) Genes with the largest context share whose risk share had the same sign in at least four of five folds in each cancer. From left to right, these genes were IL12A, NPY1R, GUCY1A2, and SYNPO2. Spearman correlation of another gene’s expression with the selected gene’s context contribution (horizontal) and expression (vertical) is shown. Below, Hallmark gene-set enrichment on the context correlations; color, normalized enrichment score (NES); size, −log₁₀ false discovery rate (FDR). (**D**) Own-expression and context contributions of NPY1R to predicted log-hazard in BRCA, by estrogen receptor (ER) status from immunohistochemistry. P-values, Wilcoxon test.

Because the encoder builds each gene’s representation from the whole expression profile, a gene token can carry signal beyond the gene’s own expression. We therefore split each gene’s contribution to the risk score into a part explained by its own expression and a residual context part (Fig. 2C, Methods). We first ask whether the top 100 gene tokens with the largest risk share are relevant to the disease, comparing their OpenTargets disease association scores with a) random genes, b) genes matched on PubMed mentions to correct for bias towards well-studied genes and c) the top 100 genes identified by penalized Cox (Fig. 3B, empirical p-value against 2000 random draws of 100 genes). Other foundation models cannot be compared, as they do not retain gene identity in the transfer learning. FoundationDX genes have higher mean disease association scores than Cox-selected, random and matched genes, highest in breast and colon cancer, the best characterized by transcriptomics of the four.

To illustrate what the context carries beyond the gene’s own expression, we investigate the token with the largest context share among these top 100. We identify genes correlated with the context and perform correlation-based gene set enrichment (GSEA) (Fig. 3C). Across the four cancers some patterns recur: immune gene sets -interferon-α and -γ response, inflammatory response and allograft rejection - together with EMT and angiogenesis are found in colorectal, melanoma and sarcoma (with positive enrichment score in colorectal cancer, negative in the others). This signal cannot be read from the gene’s expression alone: the context encodes the immune and stromal state. IL12A, an interferon-γ–inducing cytokine involved in T-cell activation (*22*), which is the top hit in colon cancer, illustrates this: the genes correlating with its context component are mesenchymal and stromal (COLEC12, SULF1, VCAM1, PHLDB2; spearman r up to 0.29) and largely uncorrelated with IL12A expression itself, so the signal is not co-expression recovered by another route. Its enrichment is led by epithelial–mesenchymal transition (NES 2.21, adjusted p = 7.8 × 10⁻³⁸), then angiogenesis and immune sets.

We also find tumor-specific signal: early estrogen response in breast, oxidative phosphorylation and MYC targets in sarcoma. In breast cancer the token with the largest context share is NPY1R, an estrogen-induced gene that is highest in luminal A tumors and predicts endocrine sensitivity and better survival in ER+ breast cancer (*23*). Its context component largely re-expresses NPY1R’s own axis: genes co-expressed with NPY1R are inversely related to its residual (Fig. 3c), and the residual ranking is enriched for early estrogen response and reactive oxygen species. ER status, which the model never sees, provides an independent ground truth for this context: NPY1R’s context contribution differs between ER+ and ER− tumors (Wilcoxon p = 6.3 × 10⁻⁸) and lowers risk only in ER+ tumors (Fig. 3D), whereas the own-expression component differs far less (p = 0.003), so the separation lies mainly in the context.

SYNPO2 has been described in sarcoma (*24*) as prognostically informative, though its relation to Myc and oxidative phosphorylation is unclear. GUCY1A2 in melanoma is our only hit without a literature link; whether it represents novel biology cannot be determined.

The examples are chosen unbiasedly, purely by largest context share, not for biological relevance. They show what decomposition makes possible: analysing in which context a gene matters, separate from what expression alone reveals.

### FoundationDX outperforms other models *out-of-domain*

FoundationDX thus learned a representation of the tumor’s biological state that, in addition to the expression of certain genes, carries prognostic signal of its own. Such features belong to the tumor rather than to the cohort or platform, so they should survive transfer to independent cohorts, where expression-based models typically fail.

Applied without batch correction to the external cohorts of Fig. 1B, FoundationDX performs as well as in TCGA cross-validation or better (mean TD-AUC: colon 0.627 versus 0.588; sarcoma 0.654 versus 0.659; melanoma 0.598 versus 0.607; Fig. 4A; C-index in Supp Fig 5A,B). ComBat fitted across all datasets including the held-out cohort, an upper bound on what batch correction can add, raises these values only modestly (0.666, 0.668 and 0.624).

**Fig. 4.**
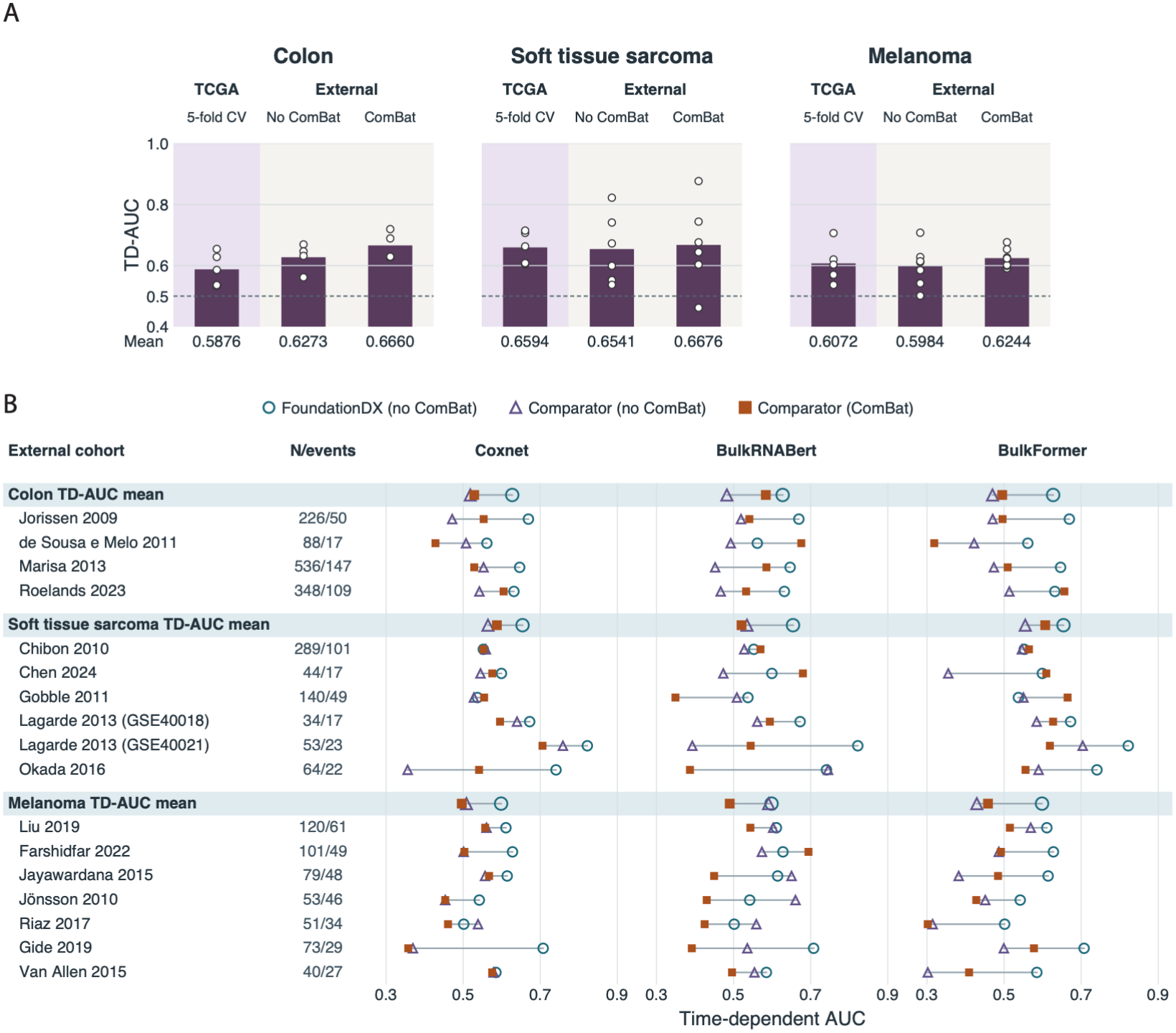
Survival prediction in external cohorts. (**A**) Time-dependent area under the receiver operating characteristic curve (TD-AUC) for FoundationDX in fivefold cross-validation on The Cancer Genome Atlas (TCGA) and in external cohorts after TCGA training, without and with ComBat. Dots, folds or cohorts; bars, unweighted means. (**B**) Models trained on TCGA and tested in four colon cancer, six soft tissue sarcoma, and seven melanoma cohorts (Table S2). Circles, FoundationDX without ComBat; triangles and squares, comparator without and with ComBat. N/events gives patients and events, and shaded rows show unweighted cohort means. In all panels, ComBat used training and held-out expression jointly, and each fold or cohort defined a time horizon targeting 20% of patients still under observation. Survival endpoints differ by cohort (Table S2).

**Fig. 5.**
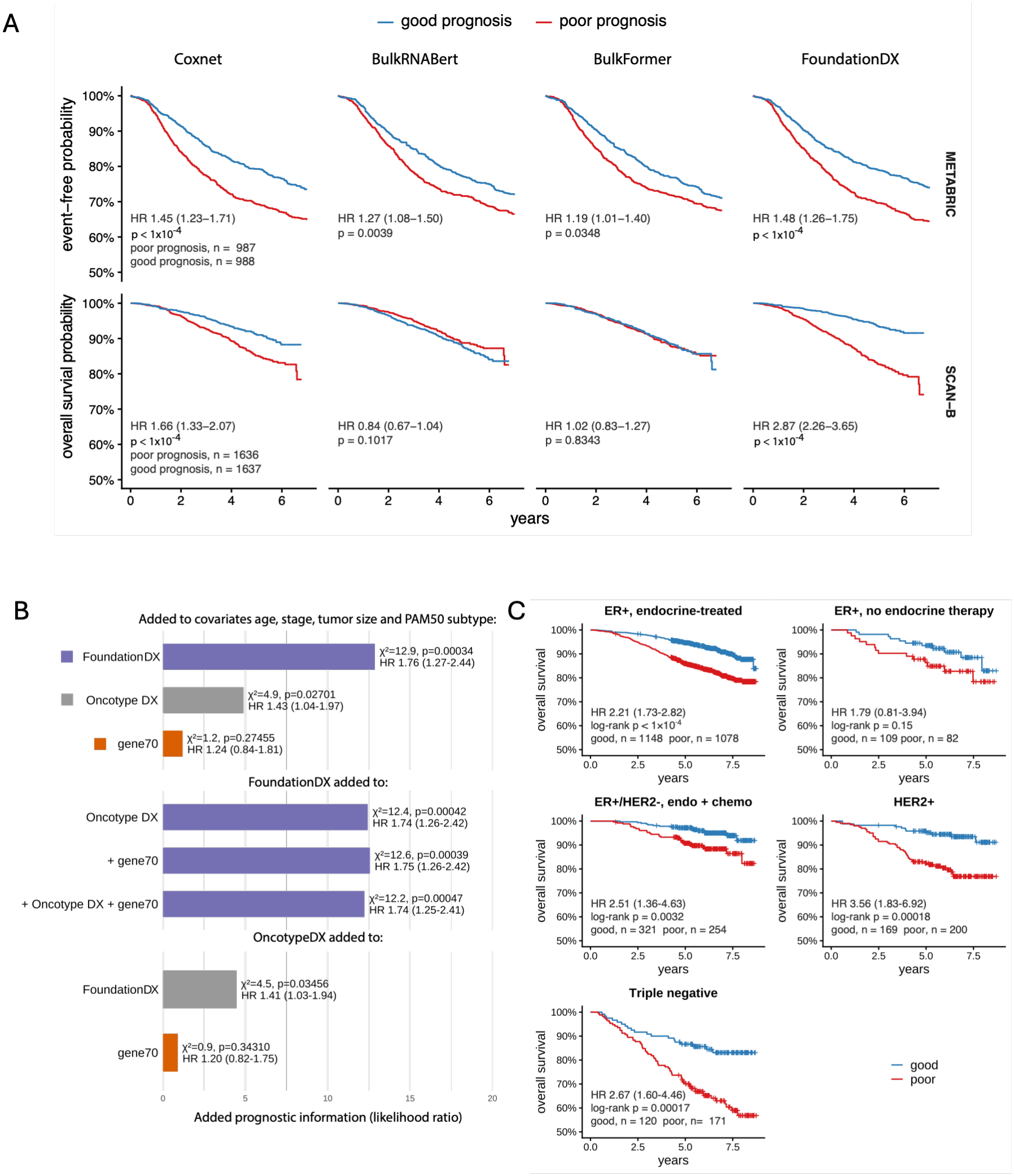
External validation and added prognostic value of FoundationDX in breast cancer. (**A**) Kaplan–Meier estimates over 7 years of event-free survival in METABRIC (top, n = 1,975) and overall survival in SCAN-B (bottom, n = 3,273) for models trained on breast cancer data from The Cancer Genome Atlas and applied without batch correction. Patients were split at the median risk score. Hazard ratios (HRs) with 95% confidence intervals compare poor with good prognosis, p-values are log-rank. (**B**) Likelihood-ratio χ² statistics for nested Cox models in SCAN-B. Top, FoundationDX and research implementations of Oncotype DX and the 70-gene signature (gene70), each added to age, stage, tumor size, and PAM50 subtype. Middle, FoundationDX added to models that also include one or both signatures. Bottom, Oncotype DX added to models that also include FoundationDX or gene70. (**C**) Overall survival by FoundationDX prognosis group in five overlapping SCAN-B subgroups defined by estrogen receptor (ER) status, HER2 status, and treatment. Tick marks, censoring; counts, patients/events.

The comparator models do not transfer as well. Across 17 external cohorts, FoundationDX reaches a mean TD-AUC of 0.625, against 0.531 for Coxnet, 0.546 for BulkRNABert and 0.483 for BulkFormer, and is better in 15, 13 and 16 cohorts, respectively (Wilcoxon signed-rank p = 3 × 10⁻⁴, 0.015 and < 10⁻⁴; Fig. 4B; C-index in Supplementary Fig. 6A-C). ComBat applied to the comparators alone does not close the gap (FoundationDX is better in 16, 13 and 13 cohorts, respectively). The comparators are also unstable across cancer types: BulkRNABert matches FoundationDX in melanoma but falls to 0.483 in colon, and BulkFormer is below chance in melanoma (0.429). Only FoundationDX performs robustly across all cancer types and conditions. This was not explicitly trained for; no domain label, no target cohort and no batch correction enters FoundationDX at any stage, so the robustness is a property of the representation and its readout rather than of an adaptation step. That is also why it holds in cohorts the model has never seen, which is the setting in which expression classifiers have repeatedly failed.

### FoundationDX predicts breast cancer prognosis across different platforms and time periods

Our most detailed analysis concerns breast cancer, where expression-based prognostic assays are included in clinical guidelines and routinely used (*25*) and large external validation cohorts are available.

To test robustness to platform and cohort shift, we apply the TCGA-BRCA model unchanged to METABRIC and SCAN-B, which differ from TCGA in population, most in METABRIC (microarray profiling; tumors collected 1977–2005). Splitting each cohort at its median predicted risk, FoundationDX separates outcome in both (METABRIC HR 1.48, 95% CI 1.26– 1.75; SCAN-B HR 2.87, 2.26–3.65; both p < 1 × 10⁻⁴; Fig. 5a). In METABRIC every model separates risk groups: FoundationDX matches penalized Cox (1.48 vs 1.45) and outperforms BulkRNABert (1.27) and BulkFormer (1.19). In SCAN-B the foundation-model comparators fail: neither BulkRNABert (HR 0.84, 0.67–1.04) nor BulkFormer (1.02, 0.83–1.27) separates the two halves at all, while FoundationDX exceeds penalized Cox (1.66, 1.33–2.07) with non-overlapping confidence intervals.

### FoundationDX adds prognostic signal to known classifiers

A median split measures how well a model ranks patients, but a clinical classifier needs a fixed threshold: published breast cancer classifiers typically assign a poor or good prognosis to guide treatment. We set the FoundationDX threshold on TCGA alone as the one with the highest hazard ratio that remains significant after Bonferroni correction, and never refit it. This classifies 22.0% of patients as poor prognosis in TCGA (HR 1.98, 95% CI 1.46–2.67, p = 1 × 10⁻⁵). We then test it in independent cohorts, against the assays already in use (Fig. 5b) and within the clinical and treatment-defined groups in which such assays are applied (Fig. 5c). Applied unchanged, it gives a significant split in both METABRIC (HR 1.29, p = 0.03) and SCAN-B (HR 2.35, p = 5 × 10⁻⁷). The lower METABRIC HR is expected, as treatment advances such as HER2-targeted therapy have improved the prognosis of many historically poor-prognosis groups (*26*).

In SCAN-B, research reimplementations of the gene70 signature (the basis of MammaPrint) and of Oncotype DX are available for the same patients (*27*), allowing a matched comparison, though not a true benchmark: these are not the proprietary clinical assays, and FoundationDX is trained on a contemporary cohort while the signatures are fixed. Using likelihood-ratio tests of nested Cox models, we ask what each adds beyond clinical variables and PAM50 subtype (Fig. 5B). FoundationDX adds the most (χ² = 12.9, p = 3.4 × 10⁻⁴; HR 1.76, 95% CI 1.27– 2.44), Oncotype DX less (χ² = 4.9, p = 0.027) and gene70 nothing significant (χ² = 1.2, p = 0.27). FoundationDX keeps its contribution when added to either signature or both (all p < 5 × 10⁻⁴), whereas Oncotype DX adds only a small amount beyond FoundationDX (p = 0.035) and gene70 none (p = 0.34).

FoundationDX separates overall survival in every group: ER+ endocrine-treated patients (HR 2.21, 95% CI 1.73–2.82, p < 1 × 10⁻⁴), ER+/HER2− patients receiving endocrine therapy and chemotherapy (2.51, 1.36–4.63, p = 0.003), HER2+ disease (3.56, 1.83–6.92, p = 2 × 10⁻⁴) and triple-negative disease (2.67, 1.60–4.46, p = 2 × 10⁻⁴), where no expression-based assay is currently used; in ER+ patients without endocrine therapy we find a similar HR that, with only 25 events, does not reach significance (1.79, 0.81–3.94, p = 0.15).

A single frozen model, trained once on TCGA and never adapted, retains prognostic information across platform, population and era. It adds information beyond the signatures in clinical use today, and it separates outcome in subtypes for which no expression-based assay is routinely used. Because each contribution is attributable, FoundationDX shows where the signature applies (e.g. NPY1R lowers predicted risk only in ER+ tumors, Fig. 3D). This could contribute to defining an intended-use population, which is a requirement for a diagnostic assay and not usually recoverable from a trained model.

## Discussion

FoundationDX, a bulk gene-expression foundation model with a low-rank bilinear transfer approach, generalizes across the platform, population and cohort shifts that limit expression-based classifiers in the clinic. Within domain, simple baselines such as penalized Cox regression remain competitive, consistent with prior reports that elaborate models rarely outperform regularized linear methods on single transcriptomic datasets (*28*, *29*). The barrier to clinical use, however, is generalization rather than in-domain fit, which is where FoundationDX beats other models.

Two design choices drive this. First, the transfer approach is crucial: task-relevant information is not fully accessible through pooled representations, yet pooling remains standard. Second, the pretraining objective determines how much biology is represented. Using coherence probes, we found that combining joint-embedding and reconstruction losses with strongly restricted views gave the most informative embedding.

In breast cancer, FoundationDX extends prognostic classification to patients outside the reach of the assays in routine use. Guidelines recommend against MammaPrint and Oncotype DX for treatment guidance in HER2-positive and triple-negative tumors, for lack of definitive data (*25*). A single threshold fixed on TCGA separates survival in these groups as well, without retraining or subtype-specific tuning. The model was trained on all breast tumors, not on a preselected population, yet it learned subtype-specific signal on its own. This suggests that the training population need not be restricted in advance to the intended clinical setting, which matters because subtype-defined cohorts are small. It should be noted that these are retrospective, unadjusted prognostic associations, not evidence that decisions guided by the score improve outcomes.

Our results have limitations: they establish the generalization properties a translational tool requires, but not clinical utility for any specific indication, which requires prospective, adequately powered validation against the standard of care. Small cohorts, intrinsic to this problem, leave individual comparisons underpowered. Without task- or platform-specific adaptation, FoundationDX matches or in some settings exceeds classifiers built with extensive domain knowledge; superiority for a given question requires dedicated study.

Next steps are to incorporate clinical variables structurally, test in a defined indication whether the representation adds to stage, grade and standard markers, and validate the biological signals underlying its performance. Because the joint-embedding objective aligns a representation with a target that need not be gene expression, the approach extends to imaging, histopathology or clinical outcome. FoundationDX is not a single clinical tool but a principled way to make the large, fragmented body of existing expression data usable for the generalizable predictors that personalized oncology has long promised and rarely delivered.

## Materials and Methods

FoundationDX was developed as a foundation-model framework for bulk gene expression profiles. The foundation model is a Set Transformer(*30*) trained with joint-embedding alignment and cross-view expression reconstruction. The supervised transfer learning mechanism is a low-rank bilinear (LRB) readout that retains gene identity instead of compressing all gene tokens into a single pooled vector. We pretrained the FoundationDX encoder on a cancer-enriched subset of ARCHS4. For supervised prediction, we froze the encoder and trained anLRB head on the contextual gene tokens.

The following sections describe the final FoundationDx architecture and pretraining strategy. Alternative design choices, including encoder architecture, embedding dimensionality, view sampling and pretraining objectives, together with the rationale for selecting the final configuration, are described in the (Supplementary Table 1 and Supplementary Fig. 2).

### ARCHS4 cancer expression dataset

We used human gene expression profiles and associated metadata from ARCHS4 v2.5(*14*). We retained transcriptomic libraries with a single-cell probability below 0.5 and a tissue mentioned in the sample characteristics or source name. We excluded cell-line and cell-type descriptions, matches to human cell-line names in Cellosaurus release 51(*31*), and expression profiles from organoids, xenografts and explants. We classified the remaining profiles by metadata keywords, giving explicit healthy and adjacent-normal annotations priority over cancer annotations, followed by other disease annotations. We retained the 25,627 profiles classified as cancer.

The cancer-enriched ARCHS4 matrix contained 25,627 expression profiles and 19,664 gene columns in TPM units. When multiple source columns mapped to the same symbol, deterministic suffixes were added to preserve column identity. FoundationDX used a fixed vocabulary of 19,205 genes aligned to The Cancer Genome Atlas (TCGA)(*32*) pan-cancer expression matrix. The data were split at the profile level in an approximately 90:10 ratio using NumPy’s random number generator with seed 0, yielding 23,064 training and 2,563 validation profiles. We calculated gene expression means and standard deviations based on the training partition and used these to standardise both training and validation partitions.

For the expression values of gene *g* and expression profile *i*, non-negative TPM values were transformed as

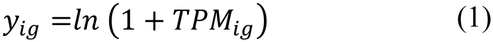

We calculated the gene-wise means 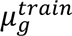 and standard deviations *σ_g_* of the log-transformed expression values on the training partition and used these to standardise both training and validation profiles as

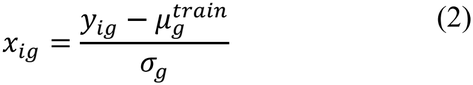

### FoundationDX architecture

### Input gene tokens

Each gene *g* in the model vocabulary was assigned a learned gene identity embedding *e*_*g*_ ∈ ℝ*^d^*, with *d* = 128, shared across all expression profiles. Gene identity embeddings were learned de novo during pretraining without using pathway membership or other external annotations. For profile *i*, the standardised expression value *x_i_*_*g*_ of gene *g*, a scalar, was mapped to the same *d*-dimensional space using an affine projection with learned weights *W_x_* ∈ ℝ*^d^*^×1^ and bias *b_x_* ∈ ℝ*^d^*, shared across all genes and profiles. The projected expression value was added to the gene identity embedding to give the combined embedding *u_i_*_*g*_ ∈ ℝ*^d^*

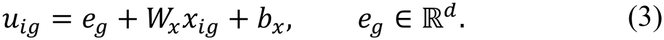

Layer Normalisation (LN) (32) was then applied independently to each combined embedding, across its *d* components, to obtain the input gene token ℎ_*ig*_^(0)^ ∈ ℝ*^d^*:

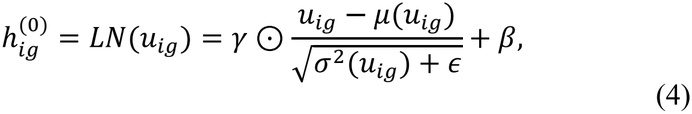

where *μ*(*u_i_*_*g*_) and *σ*^2^(*u_i_*_*g*_) are the mean and variance across token dimensions, *ε* is a numerical-stability constant, ⊙ denotes element-wise multiplication, and *γ* and *β* are learned parameters with *β*, *γ* ∈ ℝ*^d^*. LN does not calculate statistics across profiles or genes and is distinct from the gene-wise standardisation applied to the expression matrix. No positional encoding was required because gene identity was carried by *e*_*g*_.

### Set encoder and pooling

The encoder follows the Set Transformer, which is built from a single component, the multihead attention block (MAB). A MAB takes a set of queries *Q* and a set of keys *K*, lets each query attend to the keys with multi-head attention (MHA) (*33*), and then applies a feed-forward network (FFN), with a residual connection and layer normalisation after each step:

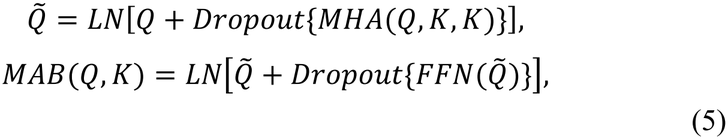

Following the original Transformer architecture(*34*), the feed-forward network mapped each token from *ℝ^d^* to *ℝ^4d^*, four times the embedding dimension (*d* = 128, 4*d* = 512). It applied GELU activation(*35*) followed by dropout and projected the representation back to *ℝ^d^*. Dropout with probability 0.1 was applied to the attention weights, after the GELU activation and to both residual branches before addition.

Computing attention between all pairs of gene tokens in a complete expression profile of 19,205 genes would require nearly 369 million attention scores per head per layer. We therefore used induced set attention blocks (ISABs), which introduce a bottleneck for information exchange between genes through a fixed number of learned inducing vectors. This reduces the computational complexity of attention from quadratic to linear in the number of input genes while preserving one output token per gene. Let *X* ∈ ℝ*^G^* ^×^ *^d^* denote the *G* tokens of a profile at the input of a ISAB. An ISAB routes attention through a small set of learned inducing vectors *I*: the inducing vectors first attend to the gene tokens *X*, giving a summary *M* = *MAB*(*I*, *X*), and the gene tokens then attend to that summary, *MAB*(*X*, *M*). The encoder stacked four ISABs, each with four attention heads, 128 inducing vectors and dropout 0.1. The encoder can process variable-length subsets of the pretrained gene vocabulary. It is permutation equivariant, permuting the input tokens together with their gene identifiers permutes the output tokens in the same way, while the pooled representation is permutation invariant, that is, unchanged by the permutation.

After the fourth ISAB layer, each input gene token had been updated using information from the other genes in the input. We refer to these output vectors as gene tokens. The contextual gene token *H_i_*_*g*_ represents gene *g* in profile *i*, and the collection of these tokens forms the matrix *H_i_*. Two patients with identical expression of a given gene can therefore have different contextual gene tokens for that gene if their expression profiles differ elsewhere.

During pretraining, we jointly trained the pooling by multi-head attention (PMA) module with the encoder. A single learnable query vector attended to the contextual gene tokens of each input view to produce a 128-dimensional pooled representation used for the pretraining objectives. For downstream prediction, we evaluated the pretrained PMA representation alongside alternative pooling strategies and the proposed LRB head, which operates directly on the contextual gene tokens before pooling. Profile-level representations were obtained by multi-head attention (PMA), trained jointly with the encoder.

### Joint-embedding pretraining

The encoder was pretrained using three complementary objectives. An alignment loss pulled the projected representations of different gene subsets from the same expression profile towards their mean, a regularisation term Sketched Isotropic Gaussian Regularization (SIGReg) discouraged representation collapse, and a cross-view reconstruction loss predicted the expression of genes absent from the input view. A single encoder with shared weights was used across all views.

#### Views

At each update, we drew 1,000 genes without replacement from each profile in the batch to form its context set. Eight target sets of 1,000 genes each were then drawn from the complement of the context; different target sets could overlap. The encoder produced a PMA representation *z_iv_* for each view *v* = 0, …, 8 of profile *i*, with *v* = 0 denoting the context.

#### Alignment loss

A shared projector (one 256-unit hidden layer with GELU activation, 128-unit output) mapped each representation to *q_iv_* ∈ *ℝ^d^*. The alignment loss was the mean squared deviation of the nine projected views for profile *i* from their centroid 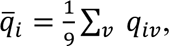 averaged over the *N* profiles in the batch and the *d* embedding dimensions:

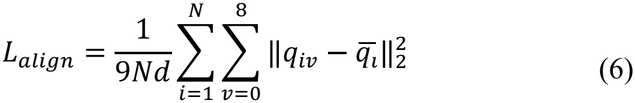

We applied SIGReg to encourage the projected embeddings to follow an isotropic standard Gaussian distribution(*15*). SIGReg measures deviations from normality along randomly sampled one-dimensional projections using a discrepancy based on the Epps–Pulley statistic(*36*).

For each view v and training update, we independently sampled *S* =256 random unit directions *a_sv_* by normalising Gaussian vectors. For a batch of *N* profiles, the empirical characteristic function along each direction was computed as

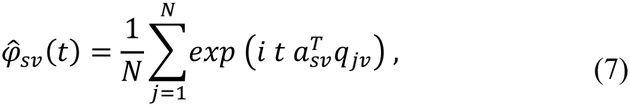

where *j* indexes expression profiles in the batch and i denotes the imaginary unit. The empirical characteristic function was compared with that of a standard Gaussian distribution, *φ*_0_(*t*) = *exp*(−*t*^2^/2). The regularisation loss was approximated as

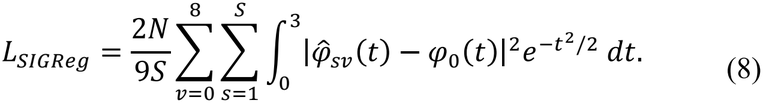

#### Reconstruction loss

A shared decoder *f* predicted the standardised expression of a gene from a view’s PMA representation concatenated with that gene’s identity embedding ***e_g_*** (a multilayer perceptron with a 256-unit input, one 256-unit hidden layer with GELU activation and a scalar output). For each expression profile *i* = 1, …, *N*, we denote the set of genes in the context view (*v* = 0) by *C*ᵢ and the set of genes in each of the eight target views (*v* = 1, …, 8) by *T*ᵢᵥ. For each of the eight context–target pairs, the context representation was used to predict the expression of the target’s genes, and the target representation to predict the expression of the context’s genes. We computed two mean squared errors between predicted and observed standardised expression values. The first was calculated over target genes predicted from the context view and the second over context genes predicted from the target view. We averaged the two errors equally across the eight context–target pairs and the *N* profiles:

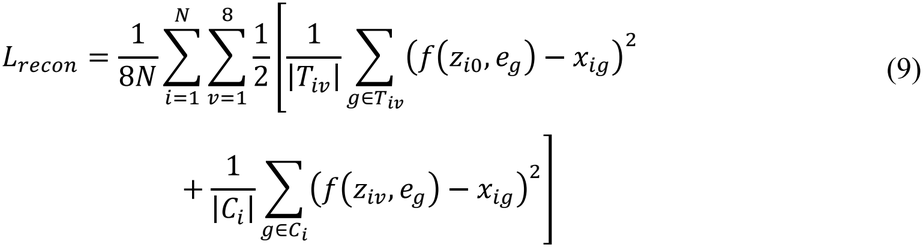

The three terms were combined as

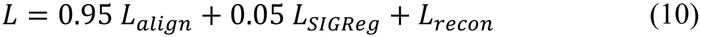

#### Optimisation and checkpoint selection

We trained for 800 epochs (576,000 updates) with AdamW(*37*), a learning rate and weight decay of 10⁻⁴ each, a batch size of 32 profiles, a gradient-norm limit of 1 and training seed 0. We shuffled the 23,064 profiles at each epoch and discarded the incomplete final training batch, giving 720 updates per epoch. We evaluated the combined loss on all 2,563 validation profiles at ten scheduled time points through update 72,000 and once per epoch thereafter. During continued training, we saved weights every ten epochs and whenever validation loss reached a new minimum. To ensure comparable validation losses across checkpoints, we set the random seed to 17 at the start of each validation run, keeping the sampled views and projection directions fixed across evaluations. We selected the lowest validation loss at update 558,000 (epoch 775). We froze that encoder for the main supervised analyses. The untrained control used epoch 0.

### TCGA pan-cancer expression

We obtained gene-level RNA-seq expression data for TCGA from the recount3 project(*38*). The curated TCGA pan-cancer matrix contained 10,053 expression profiles from 9,941 patients and had 19,252 gene columns. For the mutation benchmark, in case there were multiple expression profiles for one patient barcode, we retained each patient’s first expression profile in file order before matching profiles to mutation labels.

### Mutation annotations

Somatic mutation calls for TCGA tumors were obtained from the GDC Data Portal(*39*). We restricted the analysis to 622 cancer driver genes included in the 2024 release of the Integrative OncoGenomics (IntOGen) catalogue(*40*). For each gene, patients were classified as mutation-positive if they carried at least one non-synonymous somatic mutation in that gene and as mutation-negative otherwise. The resulting binary mutation matrix comprised 8,741 patients. We matched mutation labels to expression profiles using the 12-character TCGA patient identifier, yielding 8,428 patients with both data types. Each combination of cancer type and driver gene defined a separate binary classification task.

### Survival outcomes of TCGA

We used clinical outcome data from the TCGA Pan-Cancer Clinical Data Resource(*41*) to define progression-free survival (PFS). We adopted the reported progression-free interval (PFI) times and counted 747 additional deaths as events when PFI was censored on the date of death.

The resulting benchmark comprised 9,661 patients and 3,968 events across 25 cancer types. For cutaneous melanoma, we analysed expression profiles from primary and metastatic tumors together in one cohort (454 patients, 322 PFS events). The benchmark comprised BLCA, BRCA, CESC, COAD, ESCA, GBM, HNSC, KIRC, KIRP, LGG, LIHC, LUAD, LUSC, OV, PAAD, PCPG, PRAD, READ, SARC, SKCM, STAD, TGCT, THCA, THYM, and UCEC.

### Soft tissue sarcoma survival task

The soft tissue sarcoma (STS) analysis comprised TCGA-SARC RNA-seq data (256 patients, 98 deaths) and six external cohorts (Supplementary Table 2). We used overall survival (OS) in TCGA-SARC, measured to death or last follow-up. We counted patients separately within each cohort, so totals across cohorts may include the same patient more than once. The six external cohorts contributed 624 patients and 229 events. Four used metastasis-free survival, one counted distant recurrence or death and one counted first distant recurrence, censoring five deaths without prior recurrence. We excluded three patients from one metastasis-free survival cohort because metastasis was recorded after death. Follow-up times were converted to months, retaining the event definition of each study.

For microarray cohorts, probes were mapped to gene symbols, retaining the lexicographically first eligible probe identifier when multiple probes mapped to the same gene. We transformed linear-scale measurements using *log*_2_(1 + *x*), first converting raw counts to counts per million. We retained previously logged values and converted base-2 values to natural-log units. Expression profiles were aligned to the 19,205-gene vocabulary of the pretrained FoundationDX encoder. Genes absent from a cohort were assigned zero after standardisation, preserving their original positions in the pretrained vocabulary.

### Melanoma survival task

For the melanoma OS analysis, we combined TCGA-SKCM expression profiles from primary and metastatic tumors into one source cohort of 453 patients with 219 deaths. The seven external studies (Supplementary Table 2) contributed 517 patients and 294 deaths. We retained the study-specific origins of follow-up where documented.

### Colorectal cancer survival task

The analysis used TCGA-COAD RNA-seq with PFS labels as the source dataset (438 patients, 145 events). The four external cohorts contributed 1,198 patients and 323 events for disease-free, recurrence-free or progression-free survival (Supplementary Table 2). We censored follow-up at 36 months in the cohort with a three-year endpoint. For microarrays, we used the first symbol in each multi-symbol annotation and the first eligible probe per gene in lexicographic order. We applied *log*_2_(1 + *x*) only to linear-scale measurements, converted base-2 values to natural-log units and aligned genes to the same vocabulary as the source dataset.

### Breast cancer survival task

For external breast cancer validation, models were fitted to TCGA-BRCA PFS (1,079 patients, 204 events) and applied to two external cohorts with relapse-free survival (METABRIC;1,975 patients, 800 events) and overall survival (SCAN-B, 2913 patients, 426 events). SCAN-B expression was taken from GSE96058 and clinical annotation from GSE202203, which reports the same tumors with longer follow-up. The two series share no sample identifier other than the SCAN-B external id, whose suffix encodes library and processing version and differs between them; samples were therefore matched on the Qxxxxxx.Cxxxxxx.Sxxxxxx core of that identifier, which matched 3006 of 3069 GSE96058 samples. Ninety-three tumors were sequenced more than once in GSE96058, for these duplicates the first recorded was used. Clinical variables, PAM50 call and survival were taken from GSE202203 throughout. Clinical subtype was defined from the clinical groups field (ERpHER2n, ERpHER2p/ERnHER2p, TNBC).

While the TCGA model was trained on progression free survival(RFI), we used overall survival in SCAN-B. The alternative endpoint within GSE202203 is relapse-free interval. However, the RFI variable censors rather than counts deaths without recorded recurrence — 269 of 370 deaths in this cohort, at a median age of 78 — so a death from any cause other than documented relapse is treated as a non-event, which is not suitable for prognosis prediction. And the RFI follow-up is far shorter: a median of 3.3 years with only 142, while OS includes 426 events over a median follow up of 6.3 years. OS is therefore both the better-powered and the better-defined endpoint in this cohort.

For the comparison between models, each cohort was split at its median predicted risk within each model separately; a median split is the only cut-off defined identically across models, and a per-model optimised threshold would confound the comparison with the choice of cut-off and produce groups of unequal size. For the classifier analyses (Fig. 5B, C), a single threshold was selected on TCGA-BRCA as the one giving the highest hazard ratio that remained significant after Bonferroni correction over the thresholds examined, classifying 22.0% of patients as poor prognosis; it was then fixed and applied unchanged to both external cohorts.

Hazard ratios, 95% confidence intervals and p-values are from Cox proportional-hazards models with the risk group as the sole covariate; survival curves are Kaplan–Meier estimates. The added value of each signature was assessed by likelihood-ratio tests between nested Cox models, with clinical variables age, stage, tumor size and PAM50 subtype as the base model.

### Evaluation of frozen representations using coherence probes

We evaluated whether biologically meaningful signals are captured by the learned embeddings across the pretraining trajectory using two coherence probes at 84 checkpoints from initialisation through 576,000 updates, with all model weights frozen. For the pan-cancer analyses, we randomly sampled 32 patients without replacement from each of 33 TCGA cancer types (1,056 patients). We used the same patients, gene sets, masks and data splits across checkpoints. Before-and-after comparisons used the initial model (epoch 0) and the checkpoint with the lowest ARCHS4 validation loss (epoch 775, 558,000 updates).

#### Pathway coherence probe

We encoded each patient’s expression profile across all 19,205 genes and ranked other genes by cosine similarity between their contextual gene tokens. We then probed whether genes in the same pathway were overrepresented in each other’s 20 gene embedding nearest-neighbour sets. We evaluated Reactome release 97(*42*, *43*) and the KEGG 2021 Human collection distributed by Enrichr(*44*, *45*) separately, retaining 835 and 267 distinct pathways, respectively, with 32–512 mapped genes. Within each collection, only genes annotated to an eligible pathway could serve as queries or neighbours. For each query gene *g* in pathway *P*, we counted the number of its 20 nearest neighbours that also belonged to *P*, denoted by *H*_g,*P*_. Under a null model in which 20 neighbours are sampled uniformly without replacement from the other eligible genes in the same collection, the expected number of same-pathway hits is

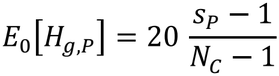

Here, *s_P_* is the number of eligible genes in pathway *P*, and *N_C_* is the total number of distinct eligible genes in collection *C* (10,659 for Reactome and 7,458 for KEGG). Excluding the query gene leaves *s_P_*-1 possible same-pathway hits among *N_C_*-1 candidates. For each expression profile and pathway, we subtracted this expectation from the mean observed hit count across pathway members to obtain the excess number of same-pathway neighbours.

We averaged these excess counts equally across pathways, then across patients within each cancer, and finally across cancers. We obtained pointwise 95% intervals from 2,000 patient bootstrap samples stratified by cancer, using the same draws across checkpoints.

#### Sample coherence probe

If the model has learned what characterises a tumor rather than the values of individual genes, one part of a patient’s transcriptome should be most compatible with the remaining part of the same transcriptome, less so with that of another patient with the same cancer, and least with that of a patient with a different cancer. The sample coherence probe measures how often this ordering holds. The JEPA loss directly optimizes similarity between views of the same patient, so the sample coherence probes verifies that (a) the JEPA objective has not collapsed (near-zero distance between views of the same patient, clearly larger distances to all other samples), and (b) that the reconstruction term of the combined loss does not degrade this structure. The ordering of same-cancer above different-cancer patients is not optimised directly, since cancer type is never provided during pretraining, so it provides evidence that the embedding captures tumor type. For this purpose we created five fixed partitions of the 19,205 genes into disjoint sets of 13,443 and 5,762 genes. We picked 32 patients for each of the cancer types present in TCGA and for each patient, we paired the expression profile of the first gene set with that of the complementary set from the same patient, the 31 other patients with the same cancer, and patients in each of the other 32 cancers. For each patient pair, we defined the matching energy as the model’s pretraining loss evaluated on the two complementary gene sets using frozen model weights, using the original weighting of the loss components and excluding batch-level regularisation. Lower energies indicated a closer match. We averaged matching energies across the five partitions and weighted cancer types equally. To enable comparisons across models with different energy scales, we evaluated the relative ordering of matching energies. We reported the percentage of patients for whom the self-matching energy was lower than the mean same-cancer energy, which was in turn lower than the mean other-cancer energy. Differences between pretraining configurations were expressed in percentage points (Supplementary Fig. 2).

### Pretraining configuration selection

We evaluated 15 pretraining configurations (Supplementary Table 1) in 16 paired comparisons using the same training seed. We assessed each configuration at six checkpoints from initialisation through 36,000 optimiser updates (50 epochs). Supplementary Fig. 2A summarises ten contrasts across eight design choices at 36,000 updates, the last checkpoint shared by all configurations. We used 64-dimensional embeddings in all comparisons except the last, in which we compared 128 and 64 dimensions. Each difference was calculated as the score for the tested setting minus the score for the alternative. Supplementary Fig. 1 shows the selected encoder architecture.

For each comparison, we calculated matching energies using either centroid alignment alone or each model’s original pretraining loss, excluding SIGReg (Supplementary Fig. 2A). We averaged matching energies over five shared gene partitions. We measured sample coherence as the percentage of patients for whom the self-matching energy was lower than the mean energy for other patients with the same cancer, which in turn was lower than the mean energy for patients with other cancers. We expressed differences in percentage points.

#### Pretraining objective

We compared three objectives using one 1,000-gene context view and one disjoint 1,000-gene target view. The joint-embedding predictive architecture (JEPA) objective combined centroid alignment with SIGReg. Adding cross-view expression reconstruction to this objective gave the highest pathway coherence scores. At 36,000 updates, the combined model yielded a mean of 0.225 same-pathway neighbours above chance for Reactome and 0.342 for KEGG among the 20 nearest genes. The corresponding values were 0.177 and 0.299 for reconstruction alone and 0.028 and 0.043 for JEPA alone. On average, the combined model assigned the lowest matching energy to views from the same patient, intermediate energy to views from different patients with the same cancer and the highest energy to views from patients with different cancers. We retained the combined objective to capture pathway structure and variation between expression profiles.

#### Gene views and number of targets

With one target view, the disjoint 70/30 split gave higher Reactome and KEGG pathway coherence scores than the disjoint 1,000/1,000 configuration at 36,000 updates. Increasing the number of target views from one to eight improved pathway coherence in all five matched comparisons for both pathway databases. With eight target views and a shared encoder, the disjoint 1,000/1,000 configuration yielded pathway coherence scores of 0.380 for Reactome and 0.403 for KEGG, compared with 0.361 and 0.397, respectively, for the independently sampled 70/30 configuration. The latter permitted overlap between context and target views, so these configurations differed in both gene coverage and overlap. We chose one 1,000-gene context view and eight 1,000-gene target views because this preserved pathway coherence while requiring the model to predict the expression of genes absent from the context. Given the extensive correlation structure of gene expression(*46*, *47*), we expected that providing 70% of the genes as context would make predicting the expression of the remaining 30% comparatively easy. Each target view was disjoint from the context, but different target views could share genes.

#### Encoder, alignment and decoder

Sharing encoder weights between context and target views gave higher Reactome and KEGG pathway coherence scores than using separate encoders in both matched comparisons. It also avoided a second set of encoder parameters. Centroid alignment, which brought the projected views of each expression profile towards their centroid, gave higher pathway coherence scores than predictor alignment in both comparisons. We therefore retained centroid alignment. We chose the simpler multilayer perceptron (MLP) expression decoder because adding gene-query attention yielded similar pathway coherence scores.

#### Embedding dimensionality

Increasing the embedding dimensionality from 64 to 128 increased the Reactome pathway coherence score from 0.380 to 0.417 and the KEGG score from 0.403 to 0.522. The percentage of patients with the expected ordering of matching energies increased from 87.31% to 95.36% (+8.05 percentage points).

We therefore selected the 128-dimensional model with the combined pretraining objective, one 1,000-gene context view, eight 1,000-gene target views disjoint from the context, a shared encoder, centroid alignment and an MLP decoder. We continued pretraining this configuration to a total of 576,000 updates.

### Comparator representation models

BulkRNABERT was evaluated from 256-dimensional embeddings generated by its TCGA-pretrained model(*9*). For mutation prediction, expression was aligned to 19,062 genes, transformed as *log*_10_(1 + *TPM*), divided by the checkpoint constant of 5.5471769 and discretised using the 64-bin configuration. A four-layer, eight-head Transformer processed the inputs. We averaged the fourth-layer gene tokens to obtain one embedding per expression profile.

BulkFormer-147M(*10*) was evaluated using one embedding per expression profile after mapping genes to its 20,010-gene vocabulary. For mutation prediction, missing genes were filled with −10 and observed values were transformed as *ln*(1 + *TPM*). We mean-pooled 2,000 selected token outputs to obtain a 643-dimensional representation. The pooled representation was classified with logistic regression in the mutation benchmark and with a linear Cox head in the survival analyses. For survival prediction, we converted the prepared log-expression values to base 10 for BulkRNABERT and natural-log units for BulkFormer without applying a second logarithm.

For the autoencoder comparator, one fully connected masked autoencoder pretrained on the ARCHS4 cancer matrix was evaluated using one latent embedding per expression profile. Its encoder mapped 19,664 input genes through a 2,056-unit hidden layer with ReLU and dropout 0.1 to a 1,028-dimensional latent space. During pretraining, 40% of input genes were replaced by −1, and reconstruction mean-squared error was calculated only at masked positions. The encoder remained frozen in downstream analyses.

### Downstream classification Driver-mutation benchmark

Driver-mutation prediction tasks required at least 100 patients with both expression and mutation data, including at least 50 patients with a positive mutation label and at least 5 with a negative label for the gene in question. Eligible pairs were ranked by the number of mutation-positive patients, then prevalence, then cancer and gene names, and the first 100 were retained. The panel comprised 49 genes across 16 cancer types. Task size ranged from 170 to 788 patients and the positive count from 70 to 399.

For each task, five stratified outer folds and three stratified inner folds were generated with shuffling and seed 0. The outer folds were shared across models and heads. For attention pooling, the both inner and outer folds, sample assignments were generated using seeds 1–5. Inner selection used the mean validation area under the receiver-operating-characteristic curve (AUROC) to tune the hyperparameters of the models. Raw baselines were balanced logistic regression and random forest(*48*). Logistic regression used an L2 penalty (scikit-learn, LIBLINEAR solver, at most 2,000 iterations)(*49*, *50*) with class weights inversely proportional to class frequency. We standardised raw *ln*(1 + *TPM*) expression per gene within each training split for logistic regression. Random forests used unstandardised log expression with class balancing in each bootstrap sample. Forests compared 300 trees with square-root feature sampling and minimum leaf sizes 1 or 3, and 500 trees with 10% feature sampling and minimum leaf size 1.

We evaluated multiple transfer learning approaches, including PMA, mean pooling, max pooling, attention pooling and an LRB head. For raw expression and the three fixed pooling methods, we selected *C* from {0.01, 0.1, 1} for balanced logistic regression. We applied no additional standardisation to the pooled representations. For trainable attention, a scoring network with a 128-unit tanh hidden layer assigned softmax weights to the tokens before linear classification. For the ARCHS4 pretrained autoencoder, gene expression values were standardised before embedding extraction using gene-wise means and standard deviations estimated from the outer training partition. The autoencoder, BulkRNABERT and BulkFormer representations were standardised within each training split for balanced logistic regression. We selected C from {0.01, 0.1, 1, 10, 100} for the autoencoder and {0.001, 0.01, 0.1, 1, 10} for BulkRNABERT and BulkFormer. All encoders remained frozen.

AUPRC was computed by trapezoidal integration of the held-out precision–recall curve. Task scores averaged the five outer-fold scores equally. Paired differences subtracted the raw-expression logistic-regression task score. The binned figures report mean differences and sample standard deviations within six quantile bins of the raw baseline AUPRC.

### Low-rank bilinear readout

For token matrix *H_i_* ∈ *R^G^*^×*d*^ and rank *r*, the LRB features and scalar outputs are given by

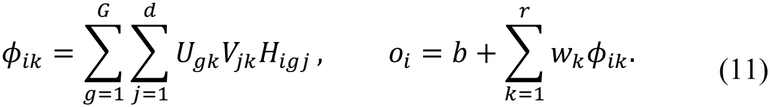

The scalar output served as the logit for binary classification and as the predicted log-risk score *o_i_* for survival prediction and the LRB head is trained separately for each task Equivalently, the effective gene-by-feature coefficient matrix was *W* = *U diag*(*w*)*V^T^*, giving *r*(*G* + *d* + 1) + 1 classifier parameters. With *G* = 19,205 and *d* = 128, this is 309,345 parameters at rank 16 and 618,689 at rank 32, compared with 2,458,241 for an unconstrained gene-by-dimension coefficient matrix. *Uϵ*ℝ^g×*r*^ and *Vϵ*ℝ*^r^*^×*d*^ were initialised from a normal distribution with mean zero and standard deviation 0.01, and the weights *w* and bias *b* with the PyTorch default for linear layers(*51*). Attention and LRB classification heads minimised class-weighted binary cross-entropy with positive weight 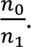. For the LRB head, ranks 16 and 32 were compared using Adam(*52*) (learning rate 3 × 10^−4^, weight decay 10^−4^, batch size 1, 8 inner epochs and 10 final epochs).

### Survival modelling and external transfer

Pan-cancer progression-free survival was evaluated separately in 25 TCGA cancer types. Five shuffled, non-stratified outer folds used seed 123. Three inner folds used seed 456 in the nested fits. All models used the same outer folds. For Fig. 2E, we standardised each model’s risk scores within each cancer type and held-out fold by subtracting the fold mean and dividing by the fold’s sample standard deviation. We pooled the standardised scores across the five folds and calculated one median per model and cancer type. Patients with scores above this median formed the high-risk group, and those with scores at or below it formed the low-risk group. We estimated one high-versus-low hazard ratio (HR) per model and cancer type over the full follow-up using unstratified Cox regression with Efron’s method for tied event times. We subtracted each comparator’s HR from the HR of the FoundationDX LRB head. Comparators were elastic-net Cox regression on raw expression (Coxnet), mean-pooled FoundationDX and BulkFormer with linear Cox heads, and BulkRNABERT with a multilayer perceptron Cox head. The within-TCGA estimates used the LRB rank selected by inner validation. To calculate the P-values reported in Fig. 2E, we compared continuous risk scores using Cox models stratified by cancer type. Risk scores were standardised separately within each cancer type and held-out fold. For each comparator, we calculated the difference in maximised log partial likelihood between FoundationDX and the comparator. Two-sided P-values were estimated using 10,000 centred paired bootstrap resamples of patients within each cancer type and fold, repeating score standardisation and Cox model fitting in each resample while retaining the original out-of-fold predictions. We applied Holm’s correction across the four comparisons. For patient *i*, let *η_i_*, denote the predicted log-risk score, *δ_i_* event indicator and *t_i_* follow-up time. For the LRB survival head, *ηi* = *o_i_*The event-normalised negative Cox partial log-likelihood used the Breslow treatment of ties(*21*, *53*). Each sum in the following expression is taken over a single training dataset.

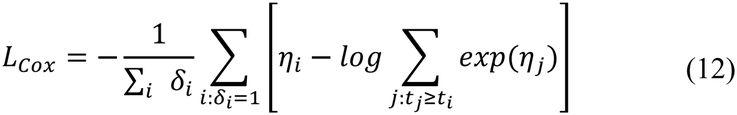

For LRB heads, complete event-time risk sets were formed within each training dataset. The nested LRB analyses compared ranks 16 and 32 using Adam at 3 × 10^−4^ and zero weight decay for ten inner-training updates, selecting by mean validation concordance. The selected rank was refitted for ten updates for internal TCGA and for 18 epochs for TCGA-to-external transfer. Training was full-batch, so one update corresponded to one epoch.

As the baseline on raw expression, we used Coxnet, an elastic-net Cox model implemented in scikit-survival(*54*, *55*) 0.27.0. Within each training partition, we retained genes with at least 25% finite values, imputed missing entries with the gene median, removed genes with post-imputation variance at or below 10⁻⁸ and standardised the remaining genes. The L1 mixing fraction was 0.1, and the penalty was fixed at 0.1 times the smallest penalty at which all coefficients are zero, without tuning (supplementary table 2). Colon transfer used TCGA-COAD PFS. Sarcoma and melanoma transfer used TCGA-SARC OS and TCGA-SKCM OS as their respective labelled sources. For each source, one head per model and correction arm was fitted and each external cohort was scored separately. For neural heads, selection used five event-stratified folds within the source. The external comparator panels compared the direct FoundationDX LRB head with Coxnet, BulkRNABERT with an MLP Cox head, and mean-pooled BulkFormer with a linear Cox head. Each published model was used with the survival head described by its authors: a multilayer perceptron for BulkRNABERT and a linear head on mean-pooled embeddings for BulkFormer.

Supplementary Table 2 lists all 19 external cohorts and their endpoints. ComBat (R package sva, version 3.54.0)(*56*, *57*) used source and unlabelled external expression data and was therefore transductive. We jointly corrected expression profiles from the TCGA training cohort and all corresponding external validation cohorts for each cancer type and gene panel, using study as the batch variable without outcome information or other covariates. Before applying ComBat, we temporarily imputed missing entries with pooled gene-wise medians. ComBat was applied only to genes with variance above 10⁻¹² overall and in every batch. After correction, we restored the original missingness mask. The direct FoundationDX route used the complete pretrained vocabulary and the frozen ARCHS4 means and standard deviations, and set unobserved entries to zero after standardisation.

We calculated Harrell’s concordance index over the full follow-up using the R package survival(*58*, *59*). Higher risk predicted earlier events and tied risks received half credit. We estimated the time-dependent area under the receiver operating characteristic curve (TD-AUC) using the cumulative/dynamic definition and marginal inverse-probability-of-censoring weights in timeROC (*60*, *61*). Within each held-out fold or cohort, we selected one horizon for all arms from follow-up times and event indicators, independently of predictions. Cases had an event by that horizon and controls remained under observation beyond it. Candidate horizons were midpoints between consecutive distinct follow-up times. We required at least five cases and five controls for the pan-cancer TCGA analysis (Supplementary Fig. 5A) and at least ten of each for all other TD-AUC comparisons, including the within-TCGA folds in Figs. 1B and 4A. We selected the eligible horizon with a control count closest to the larger of the minimum required number of controls and ⌊0.20*n* ⌋, where n is the number of patients in the held-out fold or cohort. Ties were resolved by selecting the earliest horizon. We excluded folds or cohorts without an eligible horizon from TD-AUC comparisons. The pooled HR analysis included all 125 TCGA test folds (Fig. 2E). Of these, 118 contributed to TD-AUC (Supplementary Fig. 5A) and all 125 to Harrell’s C-index (Supplementary Fig. 5B). Risk scores were standardised within each test unit and AUC was checked against the unscaled scores. AUCs were averaged equally across eligible folds or cohorts within each setting.

### Gene-level risk attribution

The LRB head computes a patient’s predicted log-risk score as a sum of contributions from individual contextual gene tokens. Each contextual gene token contains information about the gene’s own expression and the expression of other genes in the same profile. We decomposed each gene’s contribution into components associated with its own expression and its expression context.

#### Gene-level risk contribution

Using the effective coefficient matrix *W* = *U diag*(*w*) *V*^{*T*}^ defined above, the predicted log-risk score of patient i can be equivalently expressed as,

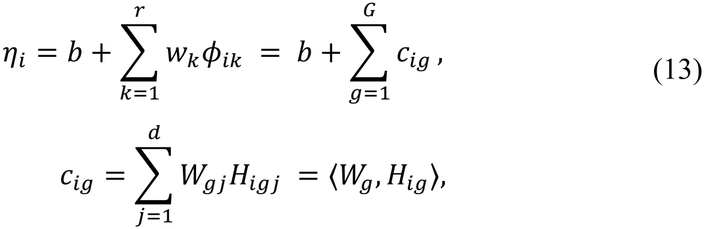

where *H_i_*_*g*_ ∈ *R*^128^ is the contextual gene token for gene *g* in profile *i*, and *W*_*g*_ is the corresponding row of the effective coefficient matrix *W*. Each *c_i_*_*g*_ is in log-hazard units, and its sign is directly interpretable: positive values raise predicted risk. The sign of the contextual gene token *H_i_*_*g*_ is not interpretable on its own.

#### Risk share

We define the risk share of gene *g* as

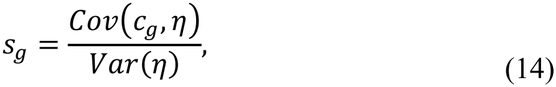

with the covariance and variance taken over the fold’s test patients. Since the bias *b* is constant across patients within a fold and covariance is linear, ∑_*g*_ *Cov*(*c*_*g*_, *η*) = *Var*(*η*), so the shares sum exactly to 1. A gene risk share is the slope from regressing c_*g*_ on η. A share can be negative when a gene’s contribution is negatively associated with the predicted log-risk score.

#### Decomposition into a gene’s own expression and context components

To separate the context from the gene’s own expression signal, we regressed each gene’s representation on a cubic polynomial of its own expression. For gene *g* in a fold, let *x*_*g*_ be its *log TPM* expression across the *n* test patients, let 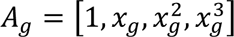 be the *n* × 4 design matrix, and let *H*_*g*_ be the *nx*128 matrix of contextual gene tokens for gene *g* across patients. We fitted *H*_*g*_ on *A*_*g*_ by ordinary least squares, which is equivalent to fitting the cubic to each of the 128 dimensions separately. This gives

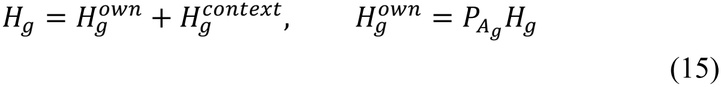

where *P_a_*_*g*_ is the projection onto the column space of *A*_*g*_. The fitted part *H*_*g*_*^own^* is the variation in the representation explained by the gene’s own expression. The residual *H*_*g*_*^context^*_t_ is what remains once a gene’s own expression is accounted for, which we call the context component. *c*_*g*_^*own*^ is the fitted value from regressing *c*_*g*_ directly on *A*_*g*_. Because the projection and covariance is linear, the risk share splits exactly into

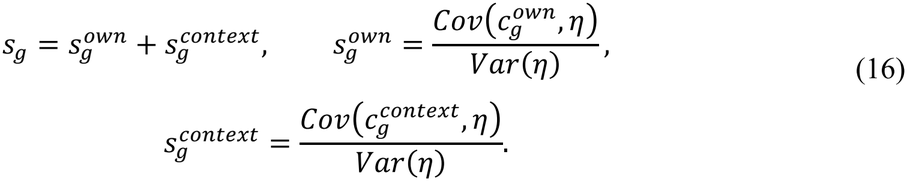

The context share *s*_*g*_*^context^* is the part of gene *g*’s risk share carried by variation in its contribution that no cubic function of its own expression can explain. By construction, *c*_*g*_*^context^* is uncorrelated with *x*_*g*_, *x*_*g*_^2^ and *x*_*g*_^3^ in the test patients, so it holds only the variation that depends on the rest of the expression profile. The context share then measures how strongly that variation tracks the patient’s overall predicted risk. This context share is an approximation: own-expression effects more complex than a cubic would also end up in the residual - overestimating the context share - while strongly coexpressed genes in the context could be fit as own-expression and the context share would be underestimated. The cubic fit and the covariances were computed on the same set of patients.

#### Goodness of the own-expression fit

We summarised the fit of the representation with a single pooled coefficient of determination,

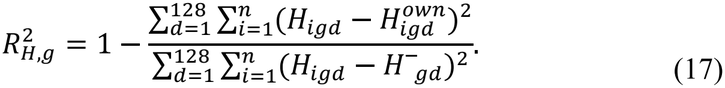

with residual and total sums of squares pooled over all 128 dimensions *d* and patients *n*, where 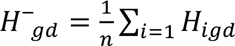 is the mean of dimension *d* of the representation of gene *g* over the *n* test patients. This is the fraction of the representation’s total variance explained by the gene’s own expression. Unlike an average of per-dimension *R*^2^ values, it gives low-variance dimensions proportionally little weight. The corresponding 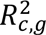 for the scalar contribution *c*_*g*_ is the fraction of the contribution’s variance explained by its own expression. Both were adjusted for the three slope parameters, 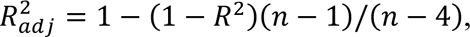 using the number of patients *n* (not 128*n*), so that values near zero mean no more than chance. The two coefficients measure different things and can diverge for the same gene token. A representation can be largely context-driven (low *R*_ℎ_^2^) while the head reads it along the direction that varies with expression (high *R_c_*^2^), or the reverse.

#### Alignment between the readout and the expression direction

We computed to which extent the LRB head reads the gene token along the direction in which the token changes with the gene’s own expression. Both directions are vectors in the same 128-dimensional space. The first is the gene-specific weight vector *W*_*g*_ ∈ ℝ^128^ for the gene, which is the direction in the contextual gene token space that the head reads out. The second is the direction in which the representation moves, on average, as expression increases, *β*_*g*_ ∈ ℝ^128^. Its *d*-th entry is the univariate least-squares slope of token dimension *d* on the gene’s expression across the *n* test patients,

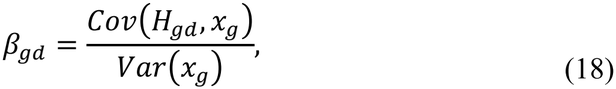

where *H*_*gd*_ denotes column *d* of *H*_*g*_ (dimension *d* across the test patients) and *x*_*g*_ is the gene’s log TPM expression. The slope was fitted without quadratic or cubic terms. We define the alignment of gene *g* as the cosine of the angle *θ*_*g*_ between these two vectors,

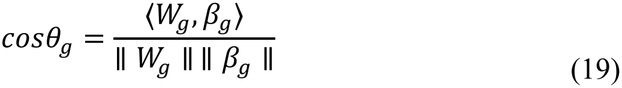

where ∥⋅∥ is the Euclidean norm. A value close to +1 means that higher expression raises the gene’s contribution to the risk score. A value close to 0 means that the representation may change with expression, but without affecting the risk score. A value close to −1 means that the representation moves against the readout, so that higher expression lowers the contribution to risk score. This captures only the linear part of the expression dependence. If the dependence is non-monotonic, *β*_*g*_ can be close to zero and the cosine becomes uninformative even when *R_c,g_*^2^ is high. The cubic *R*^2^ values cover that case.

#### Aggregation over genes

Genes were ranked within each fold by |*sg*|. For a gene set *S*, such as the top *N* genes (*N* = 50, 300 or 500), we summed the components, 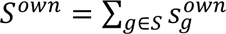 and 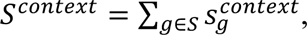 and defined the context fraction as *S^context^*/(*S^own^* + *S^context^*). When *S* is all genes, the denominator is 1 and the context fraction equals the total context share. For the cumulative curves, genes were added in rank order. The curve across folds is the ratio of the fold means of the cumulative context and cumulative total shares, rather than the mean of per-fold ratios. Per-fold ratios are unstable when the cumulative total is close to zero, which can happen for the first few genes when a top-ranked gene has a negative share.

#### Interpretation of context

For interpretation we select the gene from the top 100 genes with highest risk-share that has the largest context share. We further require the gene to have the same sign in 4 out of 5 folds (i.e. influence risk in the same manner) to make sure it has a consistent signal. We then calculate the spearman correlation of the residual with all other measured genes and perform gene set enrichment analysis with Hallmark gene sets, with the rank of the gene determined by Spearman’s rho.

#### Open Targets analysis

For each cancer we queried the Open Targets Platform GraphQL API (v4, accessed 17 december 2027) for all targets associated with the corresponding disease: colorectal cancer MONDO_0005575, breast cancer MONDO_0007254, melanoma MONDO_0005105, sarcoma MONDO_0018078. We used the literature datatype score, which derives from text-mining of Europe PMC; genes not returned by the API were assigned a score of zero, and where one approved symbol appeared under several target identifiers the maximum score was taken.

Each model’s top set was compared with two null distributions, each of 2000 draws of the same size. The first drew genes at random from the universe. The second drew genes matched to that model’s own top set on mean expression and on how widely the gene has been studied: the universe was partitioned into quantile bins of each covariate (five per covariate, up to 25 strata) and each draw reproduced the stratum composition of the selected set. The p-value is empirically determined, so the smallest p-value is 1/2001 (∼0.0005).

### Reproducibility

Random seeds were fixed at the run, fold and model-selection levels. Deterministic PyTorch operations were requested, cuDNN benchmarking was disabled, and GPU visibility was inherited from the job scheduler. The portable FoundationDX checkpoint was verified with Python 3.11.14 and PyTorch 2.6.0. Downstream fit metadata recorded the software versions for each run. Each downstream unit stored its identifiers, labels, gene order, preprocessing parameters, selected hyperparameters, fitted head and predictions.

## Acknowledgments

The authors wrote the first draft of the manuscript. LLMs was then used to revise and edit the text, including rewriting some passages and figure captions, and to check the text for consistency with the figures and tables. The study design, results and interpretation are the authors’ own. The authors reviewed and edited all AI-assisted text and take full responsibility for the content of the publication.

## Author contributions

AI (Ahmadreza Iranpour): Conceptualization, Methodology, Software, Investigation, Formal analysis, Visualization, Writing – review & editing. CMGF: Conceptualization, Methodology, Software, Investigation, Formal analysis, Visualization, Writing – review & editing. LdG: Conceptualization, Writing – review & editing. DS: Data curation, Writing – review & editing. JU: Conceptualization, Methodology, Formal analysis, Visualization, Supervision, Writing – original draft, Writing – review & editing. JdR: Conceptualization, Methodology, Funding acquisition, Supervision, Writing – review & editing.

## Data, code, and materials availability

The FoundationDX implementation, selected encoder, preprocessing statistics, analysis scripts and instructions for reproducing the figures are available at https://github.com/deRidderLab/FoundationDX.

---

**Fig. S1.**
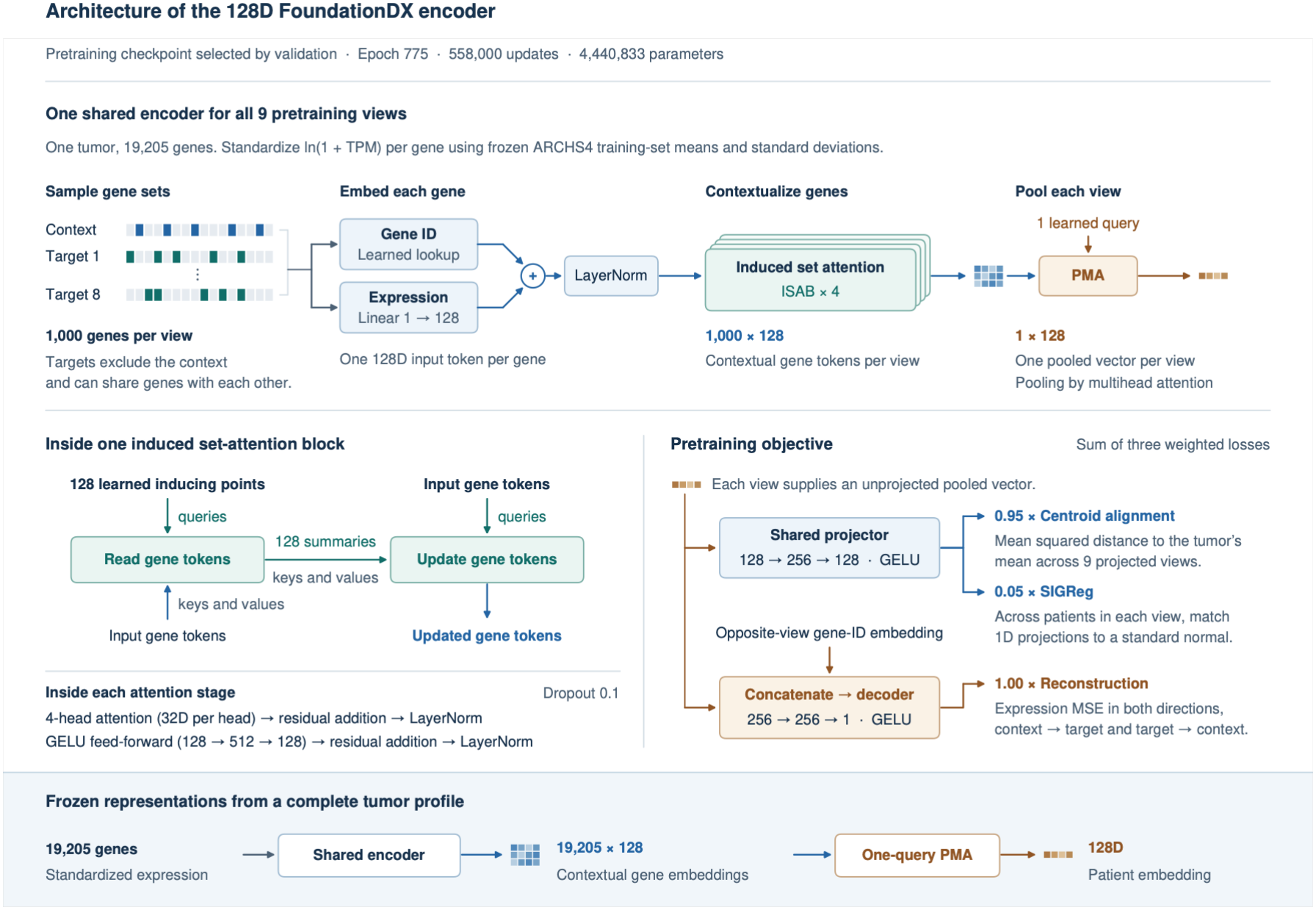
Architecture of the FoundationDX encoder. One encoder processes a context and eight targets of 1,000 genes each. Targets exclude context genes and may overlap one another. Four induced set attention blocks produce 128-dimensional gene representations. Multihead attention pools each view into one vector. Pretraining combines alignment to the centroid of the projected views, distributional regularization, and cross-view expression reconstruction.

**Fig S2.**
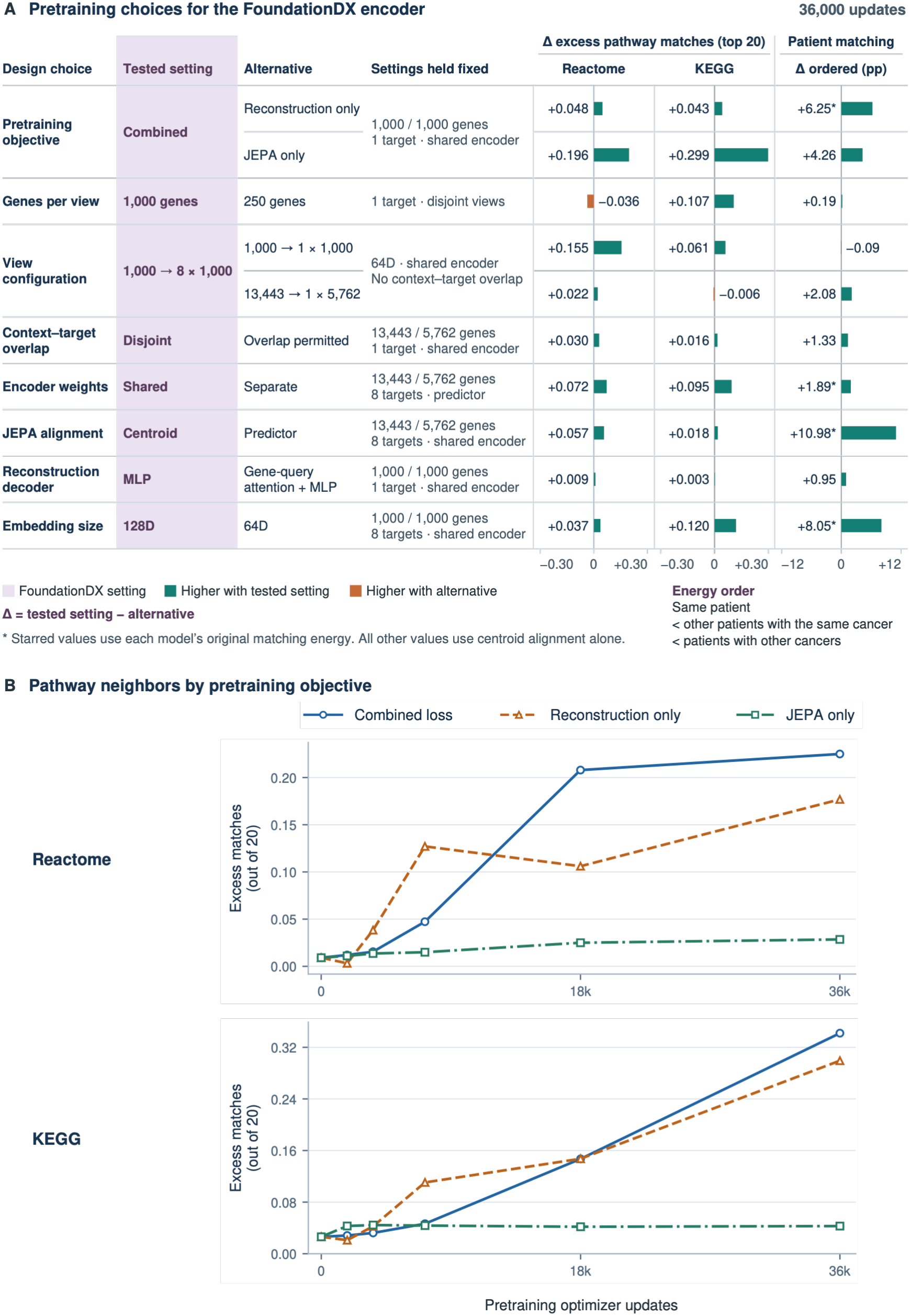
Pretraining choices and coherence probes. At 36,000 updates, the last shared checkpoint, we compared eight design choices (Table S1). Bars show the tested setting minus the alternative for nine comparisons. purple marks FoundationDX settings. All comparisons used 64-dimensional embeddings except the last, which compared 128 with 64 dimensions. **(A)** Change in the mean number of same-pathway matches above chance among each gene’s 20 nearest neighbors. We evaluated Reactome and KEGG separately in 1,056 tumors from TCGA, 32 per cancer type. The second column of bars shows change in the percentage of patients with ordered matching energies, in percentage points (pp). We averaged each model’s pairwise pretraining loss over five gene partitions. The criterion required a strict increase from the energy for the same patient to the mean for the other 31 patients with the same cancer and then to the mean across the other 32 cancers. (**B**) Retrieval of pathway numbers for Reactome and KEGG pathways for the JEPA, reconstructive and combined loss, when using a 1000 by 1000 gene view

**Fig. S3.**
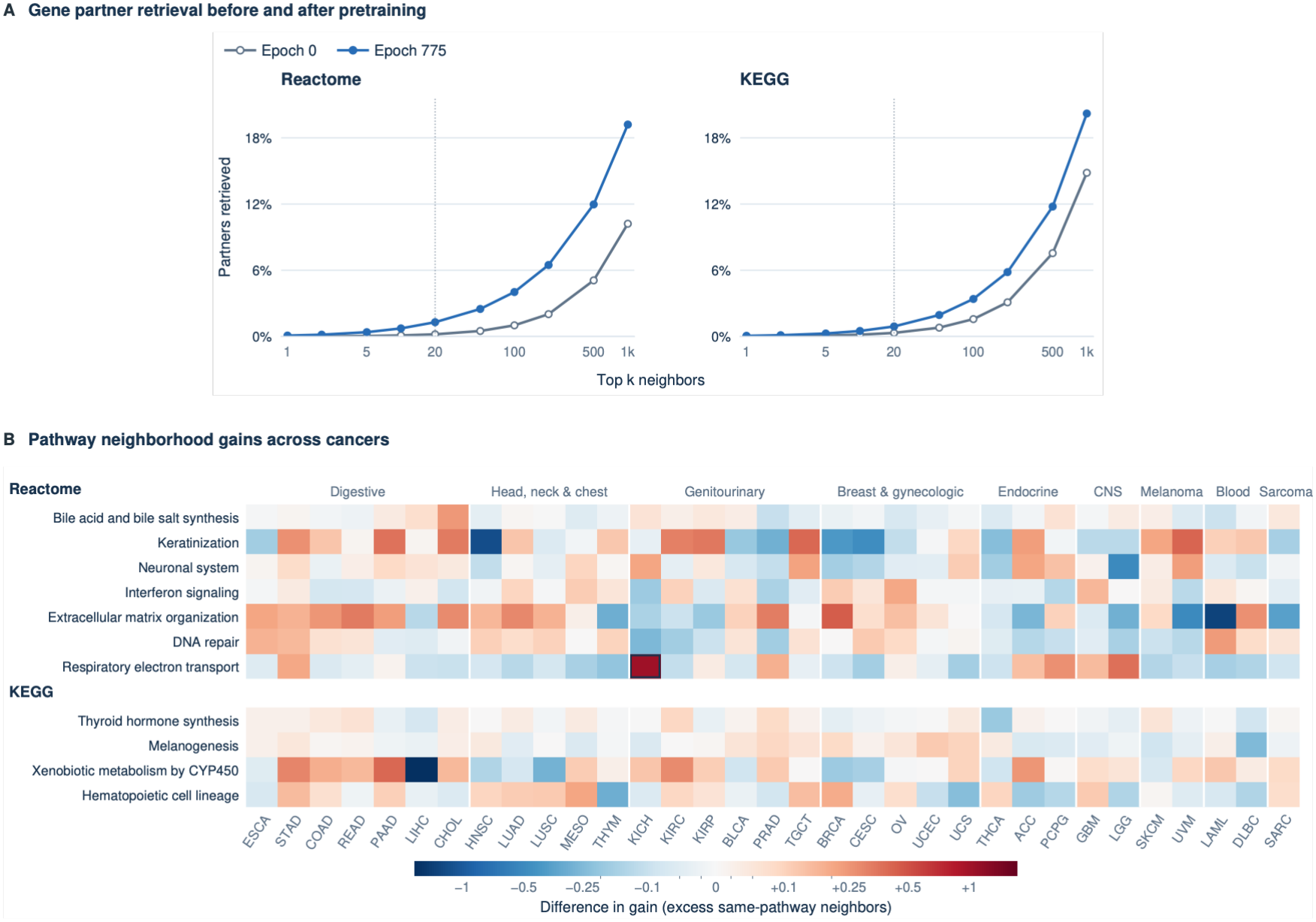
Gene partner retrieval and cancer-specific changes in pathway neighborhoods during pretraining. **(A)** Curves show the mean percentage of eligible same-pathway partners retrieved among each gene’s *k* nearest neighbors at initialization (epoch 0) and after pretraining (epoch 775). We ranked genes by cosine similarity of their representations within each tumor. For eligibility, a partner and a gene outside the pathway had to show similar coexpression with the query gene. We averaged retrieval across query genes within pathways, then across pathways and 264 tumors from TCGA, eight per cancer type. Dotted lines mark *k* = 20. **(B)** For 11 selected pathways, we measured the change from epoch 0 to epoch 775 in the number of same-pathway neighbors above chance among the 20 nearest genes. Each cell shows the mean change in one cancer minus the mean change across the other 32 cancers (32 tumors per cancer type, 1,056 total). Red indicates a larger relative gain and blue a smaller one. The outline marks respiratory electron transport in chromophobe renal cell carcinoma (KICH, Fig. 1F).

**Fig. S4.**
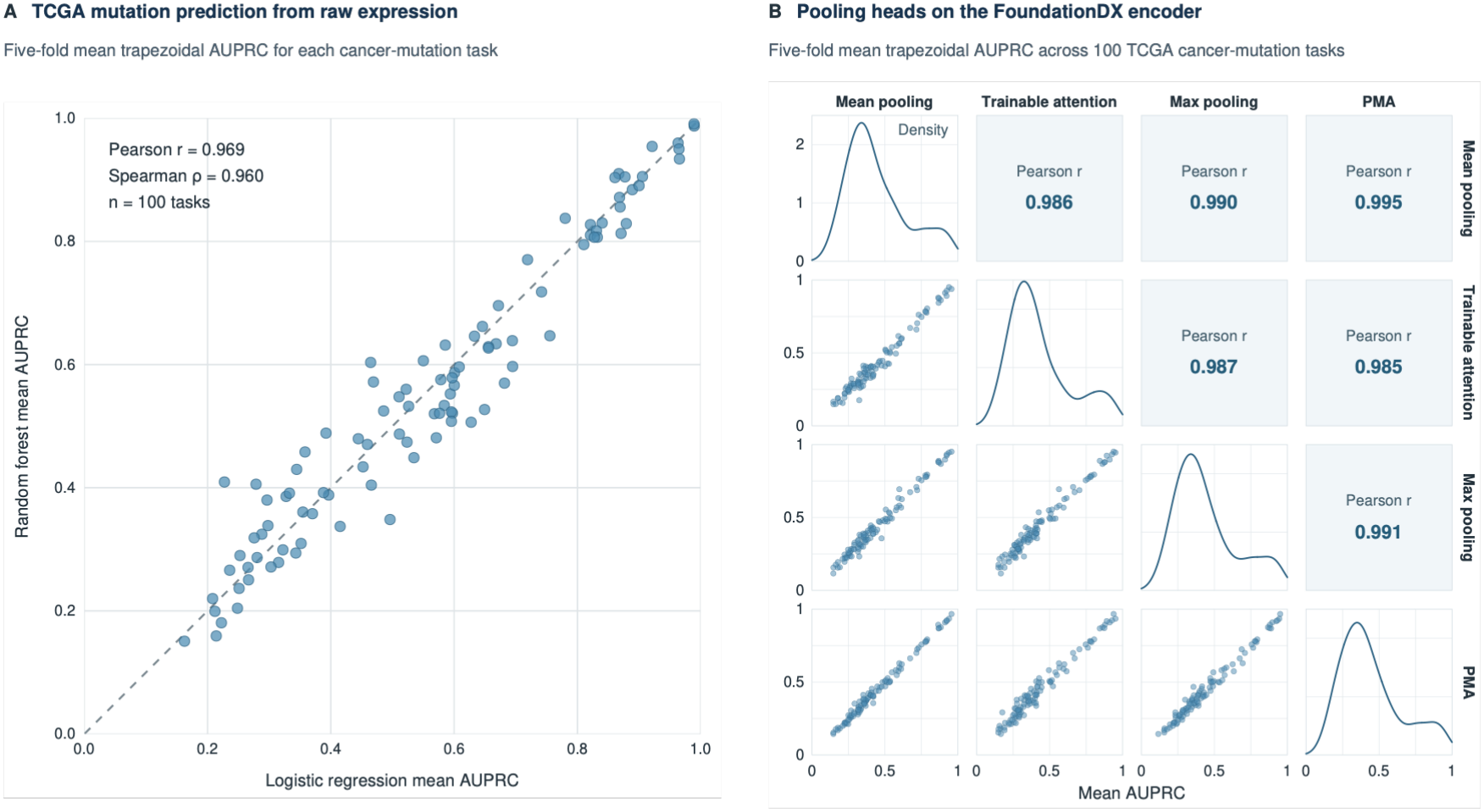
Correlation of mutation prediction performance across classifiers and pooling methods. Each point represents one of 100 cancer–gene mutation prediction tasks in TCGA. For each task, we calculated the area under the precision–recall curve (AUPRC) by trapezoidal integration and averaged the scores across five shared test folds.**(A)** Logistic regression and random forest trained on bulk gene expression yielded correlated task scores (Pearson *r* = 0.969, Spearman *ρ* = 0.960). The dashed line marks equal performance.**(B)** Mean pooling, trainable attention, max pooling, and pooling by multihead attention (PMA) used the same frozen FoundationDX encoder. The diagonal shows the distribution of task scores for each method. The lower triangle shows paired scores and the upper triangle gives Pearson correlations (*r* = 0.985 to 0.995).

**Fig. S5.**
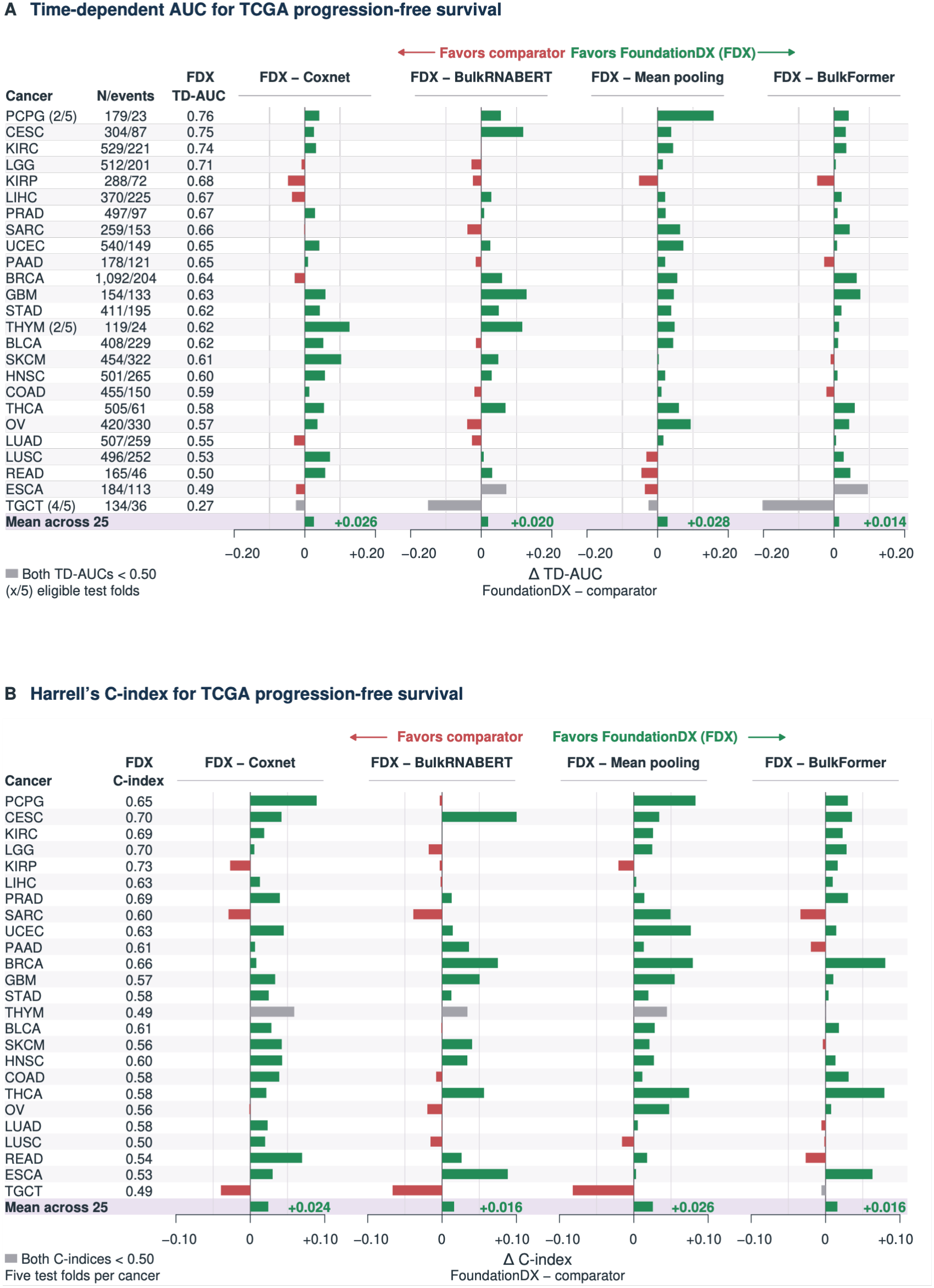
Time-dependent AUC and concordance for progression-free survival across 25 TCGA cancers. Bars show the mean score for FoundationDX (FDX) minus that for Coxnet, BulkRNABERT, mean pooling with the same encoder, or BulkFormer on matched test folds from TCGA. Green favors FDX and red favors the comparator. Gray indicates that both scores were below 0.50. Both panels order cancers by decreasing FDX TD-AUC. The bottom row weights all 25 cancers equally. **(A)** Each test fold defined one horizon for all models, targeting 20% of patients still under observation and requiring at least five events by that time and five patients followed beyond it. Of 125 folds, 118 met these criteria. Parentheses indicate the number of eligible folds when fewer than five contributed. *N*/events gives full cohort counts (9,661 patients and 3,968 events). **(B)** C-index over full follow-up, averaged across all five test folds per cancer type (125 folds).

**Fig. S6.**
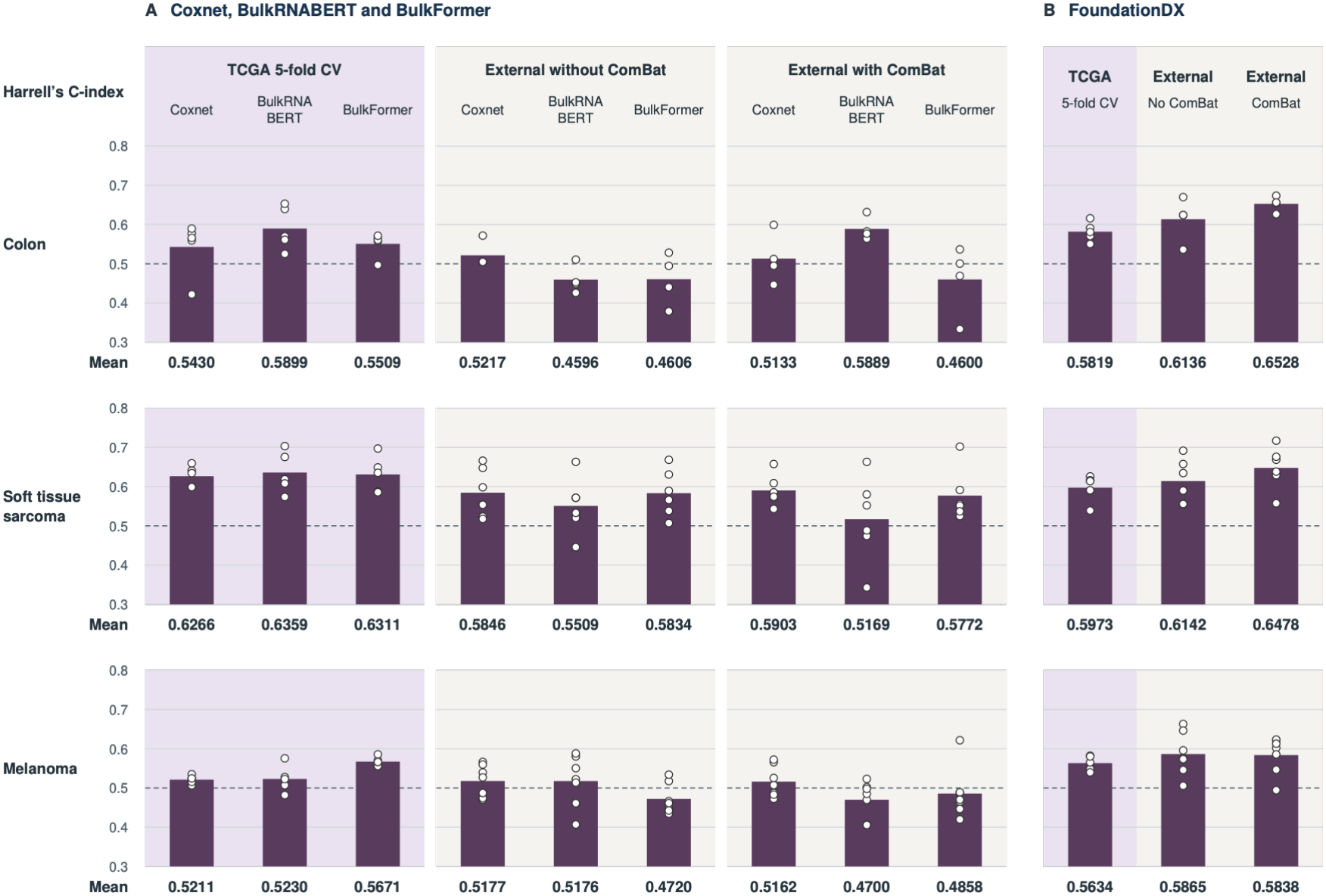
Survival concordance within TCGA and in external cohorts. We measured Harrell’s C-index for **(A)** Coxnet, BulkRNABERT, and BulkFormer and for **(B)** FoundationDX. In the purple columns, each dot represents one held-out fold in fivefold cross-validation of progression-free survival in TCGA. In the external columns, dots represent individual cohorts (four colon cancer, six soft tissue sarcoma, and seven melanoma). Bars and numbers show unweighted means across folds or cohorts. Dashed lines mark a C-index of 0.50. For external validation, we fitted each model once per cancer type and correction setting using TCGA outcomes. ComBat adjusted expression jointly across TCGA and all external cohorts of the same cancer type without using outcome labels. Survival endpoints varied by cohort (Table S2).

**Fig. S7.**
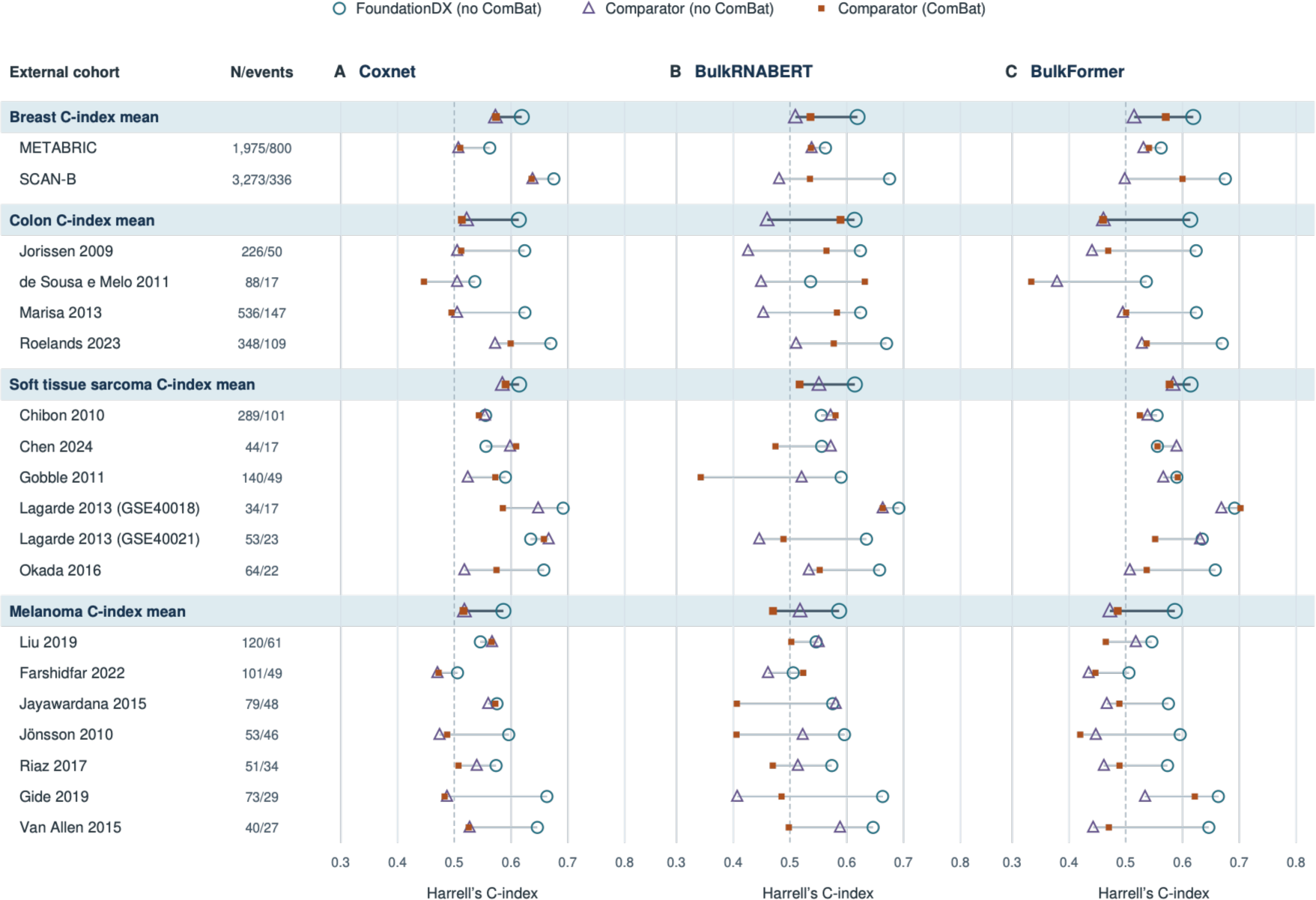
Survival concordance in 19 external cohorts across four cancer types. Models trained on TCGA were tested separately in two breast cancer, four colon cancer, six soft tissue sarcoma, and seven melanoma cohorts (7,587 patient records and 1,982 events, Table S2). Open circles show Harrell’s C-index for FoundationDX without ComBat. The comparators were **(A)** Coxnet, **(B)** BulkRNABERT, and **(C)** BulkFormer. Open triangles show each comparator without ComBat and filled squares show the same comparator with ComBat. ComBat used TCGA and external expression jointly within each cancer type, without outcome labels. Shaded rows show unweighted cohort means for each cancer type. Dashed lines mark a C-index of 0.50. *N*/events gives the number of patients and events over full follow-up for each cohort’s survival endpoint.

**Table S1.** Pretraining model configurations and matched comparisons. The table lists 14 configurations with 64-dimensional gene tokens and the selected 128-dimensional FoundationDX encoder. Supplementary Fig. 2A shows ten contrasts across eight design choices at 36,000 optimiser updates. Parameter counts cover the full pretraining models, including any registered pretraining heads and both backbones for the separate-encoder configurations.

| **Model** | **Token width** | **Loss** | **JEPA alignment** | **Encoders** | **Genes per context / target** | **Targets per context** | **Context–target sampling** | **Expression decoder** | **Parameters** |
|---|---|---|---|---|---|---|---|---|---|
| **B** | 64 | Combined | Centroid | Shared | 1,000 / 1,000 | 1 | Disjoint | MLP | 1,745,281 |
| **R** | 64 | Reconstruction only | None | Shared | 1,000 / 1,000 | 1 | Disjoint | MLP | 1,745,281 |
| **J** | 64 | JEPA only | Centroid | Shared | 1,000 / 1,000 | 1 | Disjoint | None | 1,728,640 |
| **S250** | 64 | Combined | Centroid | Shared | 250 / 250 | 1 | Disjoint | MLP | 1,745,281 |
| **S70D** | 64 | Combined | Centroid | Shared | 13,443 / 5,762 | 1 | Disjoint | MLP | 1,745,281 |
| **S70O** | 64 | Combined | Centroid | Shared | 13,443 / 5,762 | 1 | Independent | MLP | 1,745,281 |
| **M1000-64d** | 64 | Combined | Centroid | Shared | 1,000 / 1,000 | 8 | Disjoint | MLP | 1,745,281 |
| **M250** | 64 | Combined | Centroid | Shared | 250 / 250 | 8 | Disjoint | MLP | 1,745,281 |
| **M70** | 64 | Combined | Centroid | Shared | 13,443 / 5,762 | 8 | Independent | MLP | 1,745,281 |
| **P70** | 64 | Combined | Predictor | Shared | 13,443 / 5,762 | 1 | Independent | MLP | 1,761,985 |
| **P70-8** | 64 | Combined | Predictor | Shared | 13,443 / 5,762 | 8 | Independent | MLP | 1,761,985 |
| **D70** | 64 | Combined | Predictor | Separate | 13,443 / 5,762 | 1 | Independent | MLP | 3,474,049 |
| **D70-8** | 64 | Combined | Predictor | Separate | 13,443 / 5,762 | 8 | Independent | MLP | 3,474,049 |
| **Q1** | 64 | Combined | Centroid | Shared | 1,000 / 1,000 | 1 | Disjoint | Gene-query attention + MLP | 1,761,921 |
| **FoundationDX encoder** | 128 | Combined | Centroid | Shared | 1,000 / 1,000 | 8 | Disjoint | MLP | 4,440,833 |

All configurations used the same ARCHS4 v2.5 cancer RNA-seq split (23,064 training and 2,563 validation profiles). Expression in transcripts per million (TPM) was transformed as log(1 + TPM). Each of the 19,205 genes was standardised using its training-set mean and standard deviation. Each encoder used four induced set attention blocks, four attention heads, 128 inducing vectors and dropout of 0.1. Pooling by multi-head attention (PMA) used one learnable query to produce a single pooled representation per view. Training used seed 0, batches of 32 profiles, AdamW with a learning rate and weight decay of 0.0001, 32-bit floating-point precision, and gradient norm clipping at 1.
The combined pretraining objective weights cross-view expression reconstruction by 1.0, alignment by 0.95 and sketched isotropic Gaussian regularisation (SIGReg) by 0.05. The reconstruction-only objective averages the two mean squared errors for predicting standardised expression across views. The joint-embedding predictive architecture (JEPA) objective combines alignment with SIGReg. Centroid alignment brings the projected views of each expression profile towards their centroid and applies SIGReg to the projected views. Predictor alignment maps the pooled context representation to the pooled target representations and applies SIGReg to the context, prediction and targets.
A view is a set of genes from one expression profile. Disjoint targets exclude the context genes, and the 70/30 disjoint setting partitions all 19,205 genes. Independent sampling permits overlap between context and target. Multiple targets can overlap with one another. View size and target count affect the number of genes encoded per optimiser update. Separate encoders start with identical weights and each receives gradients from the joint loss. The multilayer perceptron (MLP) decoder receives a pooled representation and a gene identity embedding. The Q1 decoder uses the gene identity embeddings of the genes being reconstructed as queries over the single pooled representation before applying the MLP.
We selected the FoundationDX checkpoint at 558,000 updates (epoch 775) because it had the lowest combined loss on the full pretraining validation set.

**Table S2.** External cohorts used to evaluate survival prediction from bulk tumor gene expression. We evaluated models trained on The Cancer Genome Atlas (TCGA) in 19 external cohorts comprising 7,587 patient records and 1,982 observed events. Eleven cohorts used microarrays and eight used RNA sequencing (RNA-seq). Figures 1B, 4A–B, and S5A–B cover 17 external cohorts across colon cancer, soft tissue sarcoma, and melanoma. The cohort-level C-index comparisons also include the two breast cancer cohorts, METABRIC and SCAN-B (fig. S6A–C).

| **Cancer** | **Cohort or study** | **Data source** | **Assay** | **Expression platform** | **Endpoint** | **Patients** | **Events (%)** | **Genes observed** |
|---|---|---|---|---|---|---|---|---|
| Breast | **METABRIC** · (*62*) | EGAS00000000083 · cBioPortal | Microarray | Illumina HumanHT-12 v3 Expression BeadChip | RFS | 1,975 | 800 (40.5%) | 18,043 |
| Breast | **SCAN-B** · (*63*) | GSE96058 | RNA-seq | Illumina HiSeq 2000 and NextSeq 500 (GPL11154, GPL18573) | OS | 2913 | 426 (14.6%) | 17,761 |
| Colon | (*64*) | GSE14333 | Microarray | Affymetrix Human Genome U133 Plus 2.0 (GPL570) | DFS | 226 | 50 (22.1%) | 16,612 |
| Colon | (*65*) | GSE33113 | Microarray | Affymetrix Human Genome U133 Plus 2.0 (GPL570) | Metastasis or recurrence within 3 years | 88 | 17 (19.3%) | 16,612 |
| Colon | (*66*) | GSE39582 | Microarray | Affymetrix Human Genome U133 Plus 2.0 (GPL570) | RFS | 536 | 147 (27.4%) | 16,612 |
| Colon | **AC-ICAM** · (*67*) | coad_silu_2022 | RNA-seq | Illumina HiSeq (paired-end) | PFS | 348 | 109 (31.3%) | 16,834 |
| Soft tissue sarcoma | (*68*) | GSE21050 | Microarray | Affymetrix Human Genome U133 Plus 2.0 (GPL570) | MFS | 289 | 101 (34.9%) | 16,612 |
| Soft tissue sarcoma | (*69*) | GSE271517 | RNA-seq | Illumina NovaSeq 6000 (GPL24676) | MFS | 44 | 17 (38.6%) | 18,926 |
| Soft tissue sarcoma | (*70*) | GSE30929 | Microarray | Affymetrix Human Genome U133A (GPL96) | DRFS | 140 | 49 (35.0%) | 11,842 |
| Soft tissue sarcoma | (*71*) | GSE40018 | Microarray | Agilent-026652 Whole Human Genome 4×44K v2 (GPL13497) | MFS | 34 | 17 (50.0%) | 16,708 |
| Soft tissue sarcoma | (*71*) | GSE40021 | Microarray | Agilent-014850 Whole Human Genome 4×44K (G4112F) (GPL6480) | MFS | 53 | 23 (43.4%) | 15,924 |
| Soft tissue sarcoma | (*72*) | GSE72545 | Microarray | Affymetrix Human Genome U133A (GPL96) | First distant recurrence | 64 | 22 (34.4%) | 11,842 |
| Melanoma | (*73*) | phs000452.v3.p1 · Study tables | RNA-seq | Illumina HiSeq 2000 (v3) or HiSeq 2500 | OS | 120 | 61 (50.8%) | 16,663 |
| Melanoma | (*74*) | GSE190113 | RNA-seq | Illumina HiSeq X Ten, HiSeq 2500, HiSeq 4000 and NovaSeq (GPL16791)<sup>2</sup> | OS | 101 | 49 (48.5%) | 18,296 |
| Melanoma | (*75*) | GSE54467 | Microarray | Illumina HumanWG-6 v3.0 BeadChip (GPL6884) | OS | 79 | 48 (60.8%) | 13,988 |
| Melanoma | (*76*) | GSE22153 | Microarray | Illumina Human-6 v2.0 Expression BeadChip (GPL6102) | OS | 53 | 46 (86.8%) | 17,601 |
| Melanoma | (*77*) | GSE91061 | RNA-seq | Illumina Genome Analyzer (GPL9052) | OS | 51 | 34 (66.7%) | 17,932 |
| Melanoma | (*78*) | PRJEB23709 · Expression · Clinical | RNA-seq | Illumina HiSeq 2500 | OS | 73 | 29 (39.7%) | 17,351 |
| Melanoma | (*79*) | phs000452.v2.p1 · Expression · Clinical | RNA-seq | Illumina HiSeq 2500<sup>1</sup> | OS | 40 | 27 (67.5%) | 18,814 |

**Counts and gene coverage.** Each row counts patients with matched expression and survival data who met the primary analysis criteria. Percentages use the number of patients in that row. Events cover the full follow-up for the indicated endpoint. Totals sum the cohort counts. A gene from the 19,205-gene FoundationDX panel counted as observed if at least one patient had a finite expression value before imputation.
**Endpoints.** OS, overall survival. RFS, relapse-free survival. DFS, disease-free survival. PFS, progression-free survival. MFS, metastasis-free survival. DRFS, distant recurrence-free survival. For GSE33113, follow-up was censored at 36 months. For GSE30929, events included both distant recurrence and death without prior distant recurrence. For GSE72545, deaths without prior distant recurrence were censored.
**Study grouping.** For leave-one-study-group-out validation (Figs. 4C and S7A–B), we evaluated 20 cohorts in 18 training splits. There were five cohorts for colon cancer, seven for soft tissue sarcoma, and eight for melanoma, including one TCGA cohort per cancer. We scored each cohort separately. Each colon cancer cohort formed its own holdout group. We held out GSE40018 and GSE40021 together because both belong to GEO SuperSeries GSE40025. We also held out the Liu and Van Allen cohorts together because both belong to dbGaP study phs000452.
**Sources.** The METABRIC data in cBioPortal also draw on *(80)* and *(81)*. The Sidra–LUMC AC-ICAM cohort is labeled Roelands 2023 in the figures. GEO series identifiers begin with GSE and platform identifiers with GPL.
<sup>1</sup> Kovács et al. report the sequencer used in the Van Allen study.(*82*)
<sup>2</sup> The Farshidfar row lists the instruments reported across study sites in the original methods. The GEO platform record lists only the HiSeq 2500.

